# Glomerular alterations according to body mass index in non-diabetic glomerular disease

**DOI:** 10.64898/2026.12.12.26370333

**Authors:** Shaun G. Hong, Jinsun Lee, Donggun Kim, Jae-Ik Oh, Jung Hun Koh, Ara Ko, Min Woo Kang, Hyunah Ku, Jeong Ho Joo, Myeongseop Kim, Youmin Shin, Hong-Beom Park, Gyuri Park, Hajeong Lee, Seung Seok Han, Yaerim Kim, Jinkyung Kwon, Jeonghwan Lee, Jung Pyo Lee, Ji In Park, Jung Tak Park, Jung Nam An, Dohyun Han, Hyun Je Kim, Young-Gon Kim, Jeong Seok Lee, Kyung-Chul Moon, Sehoon Park, Dong Ki Kim KORNERSTONE investigators

**Affiliations:** Division of Nephrology, Department of Internal Medicine, Seoul National University Hospital, Seoul, Republic of Korea; Weldon School of Biomedical Engineering, Purdue University, West Lafayette, IN, USA; Department of Translational Medicine, Seoul National University College of Medicine, Seoul, Republic of Korea; Division of Nephrology, Department of Internal Medicine, Korea University Guro Hospital, Korea University College of Medicine, Seoul, Republic of Korea; Department of Biomedical Sciences, Seoul National University Graduate School, Seoul, Republic of Korea; Graduate School of Medical Science and Engineering, Korea Advanced Institute of Science and Technology (KAIST), Daejeon, Republic of Korea; Department of Transdisciplinary Medicine, Seoul National University Hospital, Seoul, Republic of Korea; Seoul AI School, a Seoul School of Integrated Sciences and Technologies University, Seoul, Republic of Korea; Department of Biomedical Sciences, Seoul National University College of Medicine, Seoul, Republic of Korea; Molecular Medicine and Biopharmaceutical Sciences, WCU Graduate School of Convergence Science and Technology, Seoul National University, Seoul, Republic of Korea; Division of Nephrology, Department of Internal Medicine, Seoul National University Hospital and Seoul National University College of Medicine, Seoul, Republic of Korea; Division of Nephrology, Department of Internal Medicine, Keimyung University School of Medicine, Daegu, Republic of Korea; Department of Internal Medicine, Seoul National University Boramae Medical Center, Seoul National University College of Medicine, Seoul, Republic of Korea; Division of Nephrology, Department of Internal Medicine, Kangwon National University Hospital, Kangwon National University School of Medicine, Chuncheon, Republic of Korea; Division of Nephrology, Department of Internal Medicine, Severance Hospital, Yonsei University College of Medicine, Seoul, Republic of Korea; Division of Nephrology, Department of Internal Medicine and Kidney Research Institute, Hallym University Sacred Heart Hospital, Anyang, Republic of Korea; Department of Medicine, Seoul National University College of Medicine, Seoul, Republic of Korea; Department of Microbiology and Immunology, Seoul National University College of Medicine, Seoul, Republic of Korea; Interdisciplinary Program in Artificial Intelligence (IPAI), Seoul National University, Seoul, Republic of Korea; Healthcare AI Research Institute, Seoul National University Hospital, Seoul, Republic of Korea; Department of Pathology, Seoul National University Hospital, Seoul, Republic of Korea; Department of Pathology, Seoul National University College of Medicine, Seoul, Republic of Korea; Division of Nephrology, Department of Internal Medicine, Seoul National University College of Medicine, Seoul, Republic of Korea; Kidney Research Institute, Seoul National University, Seoul, Republic of Korea

**Author notes:** Corresponding authors: Sehoon Park and Dong Ki Kim, Division of Nephrology, Department of Internal Medicine, Seoul National University Hospital, Seoul, Republic of Korea. (Sehoon Park); (Dong Ki Kim). These authors contributed equally (Shaun G. Hong, Jinsun Lee).

**Keywords:** body mass index, obesity, glomerular disease, podocyte, collagen VI, spatial transcriptomics, proteomics

## Abstract

**Background:** Obesity enlarges glomeruli and lowers podocyte density. The glomerular changes that accompany a higher body mass index (BMI) in non-diabetic glomerular disease have been little studied.

**Methods:** In 525 patients of the KORNERSTONE multicenter kidney biopsy cohort with IgA nephropathy, minimal change disease or membranous nephropathy, we related BMI at biopsy to glomerular size, cells and transcripts measured by single-cell-level spatial transcriptomics (95 patients), the glomerular proteome measured by mass spectrometry (309), plasma proteins measured by Olink proteomics (267) and a 40% decline in estimated glomerular filtration rate or kidney failure during follow-up (407). Zero-time biopsies of 56 living kidney donors were controls.

**Results:** With a higher BMI, the largest glomerular profile was larger (2,936 µm² per 5 kg/m²; 95% confidence interval 523 to 5,348), and podocytes formed a smaller and mesangial cells a larger proportion of podocytes, mesangial cells and parietal epithelial cells (−5.0 percentage points, −8.1 to −1.9, and 3.8, 0.5 to 7.1), most in IgA nephropathy. Podocyte density did not differ significantly, and glomeruli were also larger in patients with higher plasma leptin. Podocytes expressed more *CXCL12* and *NPR3*, and matrix transcripts were higher in glomerular and tubulointerstitial cells. In the glomerular proteome, collagen VI was higher (0.24 SD; 0.13 to 0.34), independent of glomerulosclerosis and interstitial fibrosis, together with tenascin-C and TGFBI, and its estimate had the same direction in living donor controls. Glomerular collagen VI was associated with the kidney outcome (hazard ratio 1.49 per SD; 1.06 to 2.10; 1.56 with BMI in the model), whereas BMI itself was not.

**Conclusions:** In non-diabetic glomerular disease, a higher BMI was accompanied by larger glomeruli and more mesangial cells relative to podocytes, most in IgA nephropathy, and by more glomerular collagen VI, a matrix change associated with the kidney outcome.

## 1 Introduction

Obesity is a risk factor for kidney failure [1]. Obesity-related glomerulopathy is defined by glomerular enlargement with or without focal segmental glomerulosclerosis [2]. Podocyte density is reduced in this condition [3], experimental depletion of podocytes causes glomerulosclerosis in proportion to the loss [4], and a lower podocyte density was associated with the long-term kidney outcome of these patients [5]. Glomerular enlargement with body size is also present without kidney disease, as a higher BMI was associated with a larger glomerular volume in living kidney donors [6].

The relevance of body weight is not limited to kidney disease of metabolic cause. In people with overweight or obesity without diabetes, semaglutide lowered the risk of a composite kidney outcome [7] and albuminuria in chronic kidney disease [8]. In IgA nephropathy, a BMI of 25 kg/m² or more at biopsy was associated with later hypertension and loss of kidney function [9]. These clinical findings give reason to examine the glomerular changes that accompany a higher BMI in non-diabetic glomerular disease. Mechanistically, adipose tissue may also act on glomeruli through circulating signals. Leptin, which reflects body fat [10], induced TGF-β1 in glomerular endothelial cells of the rat [11]. The extracellular matrix of adipose tissue contains more collagen VI in obese mice [12], and the transcript of the collagen VI α3 chain is higher with a higher BMI in human adipose tissue [13]. A higher BMI could therefore be accompanied by changes in glomerular cells and matrix as well as in glomerular size. In glomerular disease, BMI has been related to glomerular size by morphometry [14], whereas the glomerular cells, their transcripts and the glomerular proteins that accompany a higher BMI have been little studied in human kidneys.

We therefore examined, in patients with non-diabetic glomerular disease, the changes in glomerular structure, glomerular cells and their transcripts, and the glomerular proteome that accompany a higher BMI, whether these changes are also present in kidneys without glomerular disease, and which of them are associated with the kidney outcome.

## 2 Methods

### 2.1 Study population

The KORNERSTONE cohort is a multicenter prospective cohort and biobank of patients who undergo kidney biopsy in Korea, which collects clinical data and biospecimens at biopsy and follows the patients every year [15]. Plasma and single-nucleus RNA sequencing data came from the prospective cohort, and single-cell-level spatial transcriptomics and the glomerular proteome were generated from archival formalin-fixed paraffin-embedded biopsy tissue of patients biopsied at Seoul National University Hospital. We included patients with IgA nephropathy, minimal change disease or membranous nephropathy whose height and weight were recorded within 90 days of the biopsy (on the day of the biopsy in all but one). Of the 525 patients, 95 had single-cell-level spatial transcriptomics of a biopsy section, 309 had the proteome of laser-microdissected glomeruli, 267 had plasma proteomics and 407 were followed for the kidney outcome (Supplementary Figure S1). Patients with diabetic kidney disease were not included, because body mass acts directly on its metabolic cause, nor were patients with focal segmental glomerulosclerosis, which can be the lesion of obesity-related glomerulopathy itself [2]. A history of diabetes, taken from the medical history at the time of biopsy, was present in 41 patients, none of whom had diabetic kidney disease on biopsy, and analyses were repeated without them. Zero-time biopsies of 56 living kidney donors were analyzed as living donor controls: 24 of the same resource with spatial transcriptomics and 49 with the glomerular proteome, 17 of them with both.

### 2.2 Ethical considerations

The study was conducted in accordance with the Declaration of Helsinki and was approved by the Institutional Review Board of Seoul National University Hospital (No. 2504-168-1637). All human biospecimens were used on the basis of written informed consent.

### 2.3 Body mass index and clinical data

BMI was calculated as weight divided by the square of height. Obesity was defined as a BMI of 25 kg/m² or higher, the criterion for Asian populations adopted by the Korean Society for the Study of Obesity [16]. The estimated glomerular filtration rate (eGFR) was calculated with the 2021 CKD-EPI creatinine equation [17]. Urinary protein-to-creatinine ratio (UPCR), global and segmental glomerulosclerosis, and interstitial fibrosis and tubular atrophy were taken from the clinical record and the pathology report. The kidney outcome was a composite of a confirmed 40% decline in eGFR [18] or kidney failure (the start of maintenance dialysis or kidney transplantation, or a sustained eGFR below 15 mL/min/1.73 m²).

### 2.4 Single-cell-level spatial transcriptomics and glomerular measurements

Single-cell-level spatial transcriptomics was performed on biopsy sections with the Xenium platform [19], with the 5K panel and 100 custom add-on probes, as in our previous report [20], and cell types were annotated according to the labels of the Kidney Precision Medicine Project atlas [21]; the experimental methods are detailed in the Supplementary Methods. Periodic acid–Schiff images of the same sections were registered to the transcript data, and glomeruli were detected and outlined on these images with Glo-In-One, a published glomerulus detection and segmentation model [22]; 988 glomerular profiles of 87 patients and 384 profiles of the 24 living donor controls had an outline and at least one podocyte. For each glomerular profile we recorded the cross-sectional area, the number of cells of each glomerular cell type, the cell number per area, and the proportion of podocytes and of mesangial cells among podocytes, mesangial cells and parietal epithelial cells. Glomerular measures were analyzed for each profile with a mixed model that included a random intercept for the patient, without and with the area of the profile as a covariate. Because sections cut glomeruli at random levels, the area of the largest profile of each patient, the one closest to the glomerular equator, was also used as glomerular size [23], with the number of profiles of the patient as a covariate. Transcript counts of each cell type were summed for each glomerulus and analyzed with limma-voom [24]. Gene set enrichment was tested on the genes of each cell type ranked by their difference with BMI [25], with the Hallmark collection [26]. Arterioles were outlined on the periodic acid–Schiff images, and their lumen diameter and wall thickness were analyzed with the mixed model.

### 2.5 Glomerular proteomics

Glomeruli were laser-microdissected from biopsy sections of 309 patients and 49 living donor controls, one sample per biopsy, and analyzed by liquid chromatography–tandem mass spectrometry in eight batches; each run was normalized to its median abundance, and the batch was included as a covariate in the models (Supplementary Methods). Because the three chains of collagen VI, which assemble into one molecule, were all among the proteins associated with BMI in the analysis of the whole proteome, the mean of their standardized abundance was used as the collagen VI measure in the later analyses. Matrix proteins were classified with the matrisome database [27], gene set enrichment was tested as for the transcripts, and known interactions among proteins were taken from STRING [28]. The cell types that express a protein were taken from single-nucleus RNA sequencing of kidney biopsies of the same resource. The collagen VI measure was then related to the kidney outcome, and the inhibin beta E chain and 10 groups of co-varying proteins identified by weighted correlation network analysis [29] were analyzed for comparison.

### 2.6 Plasma proteomics

Plasma collected at biopsy, within 7 days of the procedure, was measured in 267 patients with the Olink Explore HT panel [30], as in our previous study [31]. Plates were normalized with inter-plate controls and deliveries by bridging samples, with the plate as a covariate in the models (Supplementary Methods). Values are reported in normalized protein expression (NPX) units.

### 2.7 Statistical analysis

BMI was analyzed as a continuous variable, and estimates are differences per 5 kg/m² higher BMI. Obesity was used to describe the patients and in figures, and analyses of BMI in categories are given in the Supplementary material. Plasma leptin, which reflects body fat [10], was used per 1 NPX as a second measure of adiposity. Models were adjusted for age, sex, eGFR and diagnosis, with the mass spectrometry batch for the glomerular proteome and the plate for plasma. The kidney outcome was analyzed by Cox regression stratified by diagnosis and adjusted for age, sex, eGFR and urinary protein-to-creatinine ratio. Models of living donor controls included age, sex and eGFR, and the slope of controls was compared with that of the patients in a model of both groups. The false discovery rate was controlled by the Benjamini–Hochberg method [32] within each family of tests.

## 3 Results

### 3.1 Study participants

The study included 525 patients with a BMI at biopsy, of whom 208 (40%) were obese and 41 had a history of diabetes (Table 1, Supplementary Figure S1). The living donor controls had a median BMI of 24.3 kg/m² (24 with spatial transcriptomics) and 25.1 kg/m² (49 with the glomerular proteome; Supplementary Table S1).

**Table 1.**
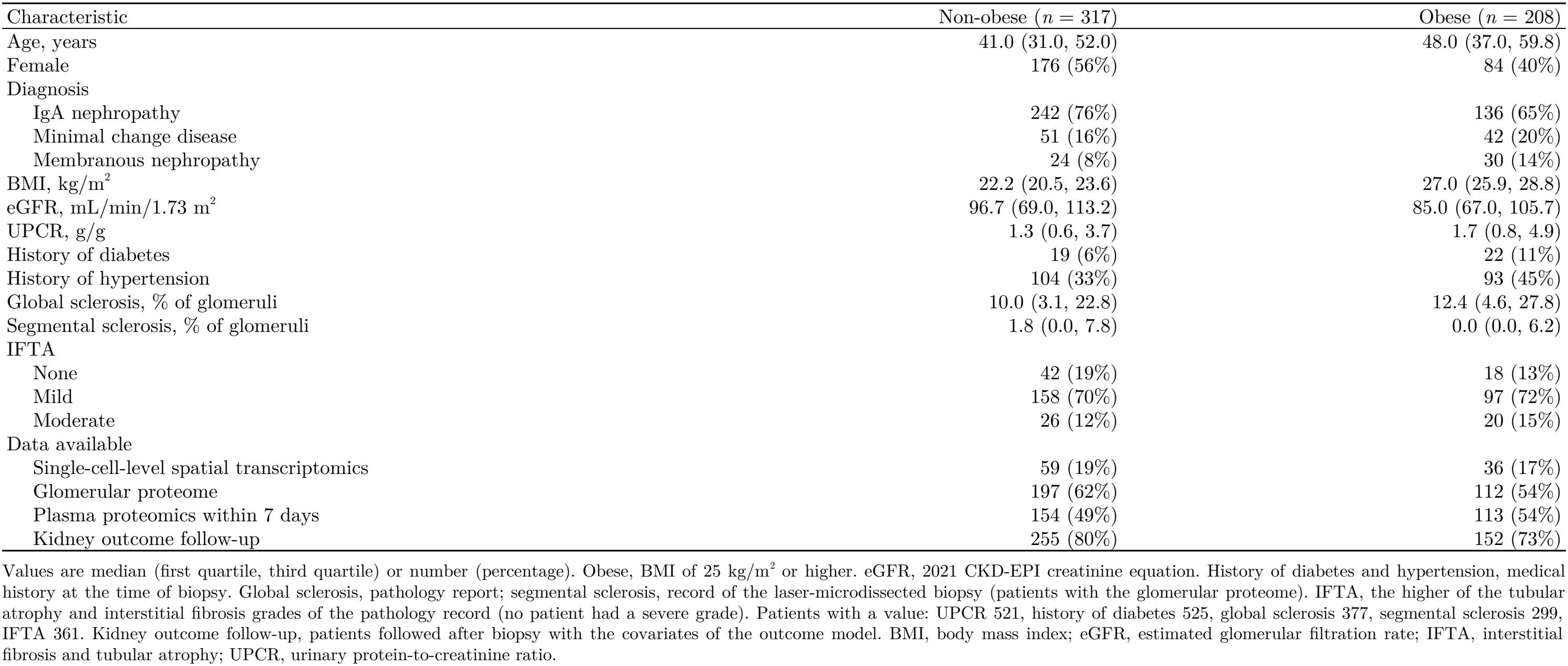
Characteristics of the patients according to obesity. Values are median (first quartile, third quartile) or number (percentage). Obese, BMI of 25 kg/m^2^ or higher. eGFR, 2021 CKD-EPI creatinine equation. History of diabetes and hypertension, medical history at the time of biopsy. Global sclerosis, pathology report; segmental sclerosis, record of the laser-microdissected biopsy (patients with the glomerular proteome). IFTA, the higher of the tubular atrophy and interstitial fibrosis grades of the pathology record (no patient had a severe grade). Patients with a value: UPCR 521, history of diabetes 525, global sclerosis 377, segmental sclerosis 299, IFTA 361. Kidney outcome follow-up, patients followed after biopsy with the covariates of the outcome model. BMI, body mass index; eGFR, estimated glomerular filtration rate; IFTA, interstitial fibrosis and tubular atrophy; UPCR, urinary protein-to-creatinine ratio.

| Characteristic | Non-obese (*n* = 317) | Obese (*n* = 208) |
|---|---|---|
| Age, years | 41.0 (31.0, 52.0) | 48.0 (37.0, 59.8) |
| Female | 176 (56%) | 84 (40%) |
| Diagnosis |  |  |
| IgA nephropathy | 242 (76%) | 136 (65%) |
| Minimal change disease | 51 (16%) | 42 (20%) |
| Membranous nephropathy | 24 (8%) | 30 (14%) |
| BMI, kg/m<sup>2</sup> | 22.2 (20.5, 23.6) | 27.0 (25.9, 28.8) |
| eGFR, mL/min/1.73 m<sup>2</sup> | 96.7 (69.0, 113.2) | 85.0 (67.0, 105.7) |
| UPCR, g/g | 1.3 (0.6, 3.7) | 1.7 (0.8, 4.9) |
| History of diabetes | 19 (6%) | 22 (11%) |
| History of hypertension | 104 (33%) | 93 (45%) |
| Global sclerosis, % of glomeruli | 10.0 (3.1, 22.8) | 12.4 (4.6, 27.8) |
| Segmental sclerosis, % of glomeruli | 1.8 (0.0, 7.8) | 0.0 (0.0, 6.2) |
| IFTA |  |  |
| None | 42 (19%) | 18 (13%) |
| Mild | 158 (70%) | 97 (72%) |
| Moderate | 26 (12%) | 20 (15%) |
| Data available |  |  |
| Single-cell-level spatial transcriptomics | 59 (19%) | 36 (17%) |
| Glomerular proteome | 197 (62%) | 112 (54%) |
| Plasma proteomics within 7 days | 154 (49%) | 113 (54%) |
| Kidney outcome follow-up | 255 (80%) | 152 (73%) |

### 3.2 More mesangial cells relative to podocytes

We first examined the composition of glomerular cells in 988 glomerular profiles of 87 patients (Figure 1a,b, Table 2, Supplementary Table S2). Among podocytes, mesangial cells and parietal epithelial cells, the proportion of podocytes was 5.0 (−8.1 to −1.9) percentage points lower per 5 kg/m² and the proportion of mesangial cells 3.8 (0.5 to 7.1) percentage points higher (Figure 1c). Glomeruli of patients with a higher BMI were thus composed of relatively fewer podocytes and more mesangial cells. The differences were largest in IgA nephropathy, the most frequent diagnosis, with a proportion of podocytes 6.7 percentage points lower per 5 kg/m² (−11.3 to −2.0) and a proportion of mesangial cells 7.8 percentage points higher (3.1 to 12.6), and the slope of the mesangial proportion was steeper than in minimal change disease and membranous nephropathy (*P* = 0.010; Figure 1d, Supplementary Results). In IgA nephropathy, glomeruli had 8.3 more mesangial cells per 5 kg/m² (1.2 to 15.3), and the number of podocytes did not differ significantly (Table 2), so the change in composition came mainly from mesangial cells. The differences had the same direction without patients with a history of diabetes, with proteinuria in the model (Supplementary Tables S4 and S5) and with BMI in categories (Supplementary Figure S2), and were larger in patients with a UPCR below 3.5 g/g or a serum albumin of 3.0 g/dL or more (Supplementary Table S5).

**Figure 1.**
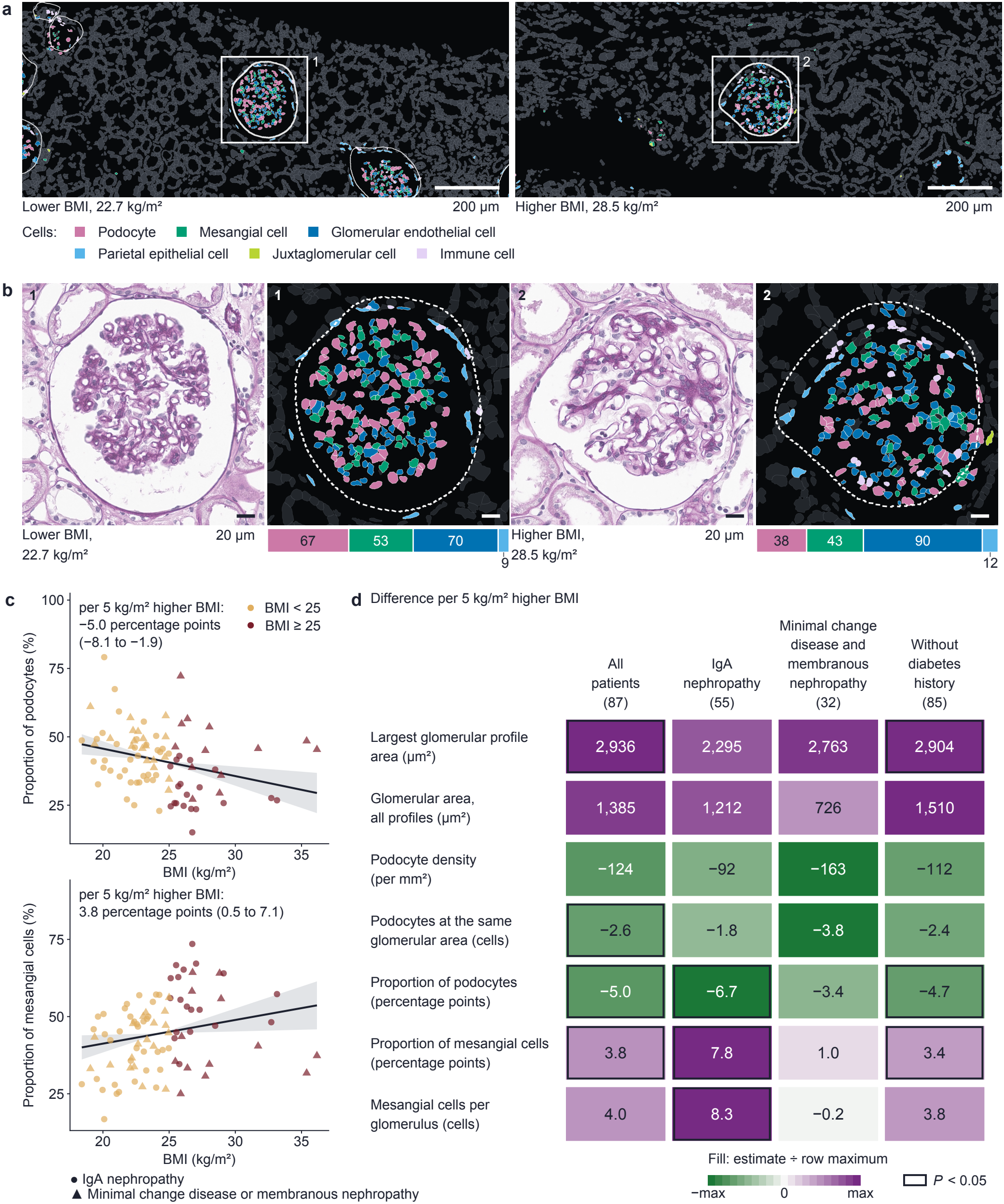
Composition of glomerular cells according to body mass index. **a**, Windows of single-cell-level spatial transcriptomic sections of a patient with a lower and a patient with a higher BMI; glomerular cell types, juxtaglomerular cells and immune cells in color (key), other cells in gray, periodic acid–Schiff glomerular outlines in white; boxes, the glomeruli of b. Scale bars, 200 µm. **b**, Periodic acid–Schiff image and cell map of the boxed glomeruli (outline dashed), with the counts of podocytes, mesangial cells, glomerular endothelial cells and parietal epithelial cells below (bars, proportions). Scale bars, 20 µm. **c**, Proportion of podocytes and of mesangial cells among podocytes, mesangial cells and parietal epithelial cells against BMI; points, patient medians (circles, IgA nephropathy; triangles, minimal change disease or membranous nephropathy); line and band, slope per 5 kg/m^2^ higher BMI of the mixed model of glomerular profiles and 95% confidence interval; printed, estimate (95% confidence interval); point color, BMI below 25 and of 25 kg/m^2^ or more. **d**, Differences in glomerular measures per 5 kg/m^2^ higher BMI in all patients, IgA nephropathy, minimal change disease and membranous nephropathy, and patients without a history of diabetes (patients in parentheses); printed, estimate; fill, estimate relative to the largest absolute estimate of the row; frame, *P* < 0.05. BMI, body mass index.

**Table 2.** Glomerular measures according to body mass index. Differences per 5 kg/m^2^ higher BMI from mixed models of glomerular profiles with a random intercept for the patient and age, sex and eGFR as covariates, with the diagnosis in all patients; rows at the same glomerular area, with the area of the profile as a covariate; largest profile, least squares for each patient with the number of profiles of the patient as a covariate. Glomerular profiles with a PAS outline and at least one podocyte: 988 profiles of 87 patients and 643 of 55 patients with IgA nephropathy; proportions among podocytes, mesangial cells and parietal epithelial cells in profiles with at least five of these cells. BMI, body mass index; CI, confidence interval; eGFR, estimated glomerular filtration rate; PAS, periodic acid–Schiff.

|  | All patients (*n* = 87) |  | IgA nephropathy (*n* = 55) |  |
| Measure | Estimate (95% CI) | *P* | Estimate (95% CI) | *P* |
|---|---|---|---|---|
| Podocyte density, per mm<sup>2</sup> | −124 (−256 to 8) | 0.065 | −92 (−275 to 91) | 0.323 |
| Podocyte density, largest profile of each patient, per mm<sup>2</sup> | −129 (−278 to 20) | 0.088 | −249 (−454 to −43) | 0.019 |
| Podocytes per glomerulus | −1.4 (−3.5 to 0.8) | 0.213 | −0.6 (−3.8 to 2.6) | 0.712 |
| Podocytes per glomerulus, at the same glomerular area | −2.6 (−5.2 to −0.1) | 0.043 | −1.8 (−5.2 to 1.6) | 0.291 |
| Mesangial cells per glomerulus | 4.0 (−0.2 to 8.1) | 0.062 | 8.3 (1.2 to 15.3) | 0.021 |
| Mesangial cells per glomerulus, at the same glomerular area | 1.9 (−1.5 to 5.3) | 0.279 | 6.0 (0.7 to 11.3) | 0.025 |
| Proportion of podocytes, percentage points | −5.0 (−8.1 to −1.9) | 0.002 | −6.7 (−11.3 to −2.0) | 0.005 |
| Proportion of mesangial cells, percentage points | 3.8 (0.5 to 7.1) | 0.022 | 7.8 (3.1 to 12.6) | 0.001 |
| Glomerular area, all profiles, µm<sup>2</sup> | 1,385 (−396 to 3,165) | 0.127 | 1,212 (−1,573 to 3,997) | 0.394 |
| Glomerular area, largest profile of each patient, µm<sup>2</sup> | 2,936 (523 to 5,348) | 0.018 | 2,295 (−1,346 to 5,936) | 0.211 |

### 3.3 Larger glomeruli with fewer podocytes for their size

The largest glomerular profile of each patient was 2,936 µm² larger per 5 kg/m² (523 to 5,348), and glomeruli of the same area had 2.6 fewer podocytes (−5.2 to −0.1), while podocyte density did not differ significantly (Figure 1d, Table 2). Glomeruli of patients with a higher BMI were thus larger and had fewer podocytes for their size. Glomerular area was also larger in patients with higher plasma leptin (1,791 µm² per 1 NPX; 556 to 3,026; Figure 2a), and glomeruli had more mesangial cells (3.6 cells per 1 NPX; 0.7 to 6.5; Figure 2b), but the proportions of podocytes and mesangial cells did not differ with leptin (Supplementary Table S2). Podocyte density and the number of podocytes at the same glomerular area were lower in patients with more proteinuria at biopsy (−169 per mm² (−291 to −47) and −2.7 podocytes (−4.7 to −0.7) per SD of log_2_ UPCR; *q* = 0.060; Figure 2c, Supplementary Table S3). Across profiles, mesangial and glomerular endothelial cells increased more steeply with glomerular area than podocytes (Figure 2d), but the proportion of podocytes was lower with BMI also at the same glomerular area (Supplementary Table S5).

**Figure 2.**
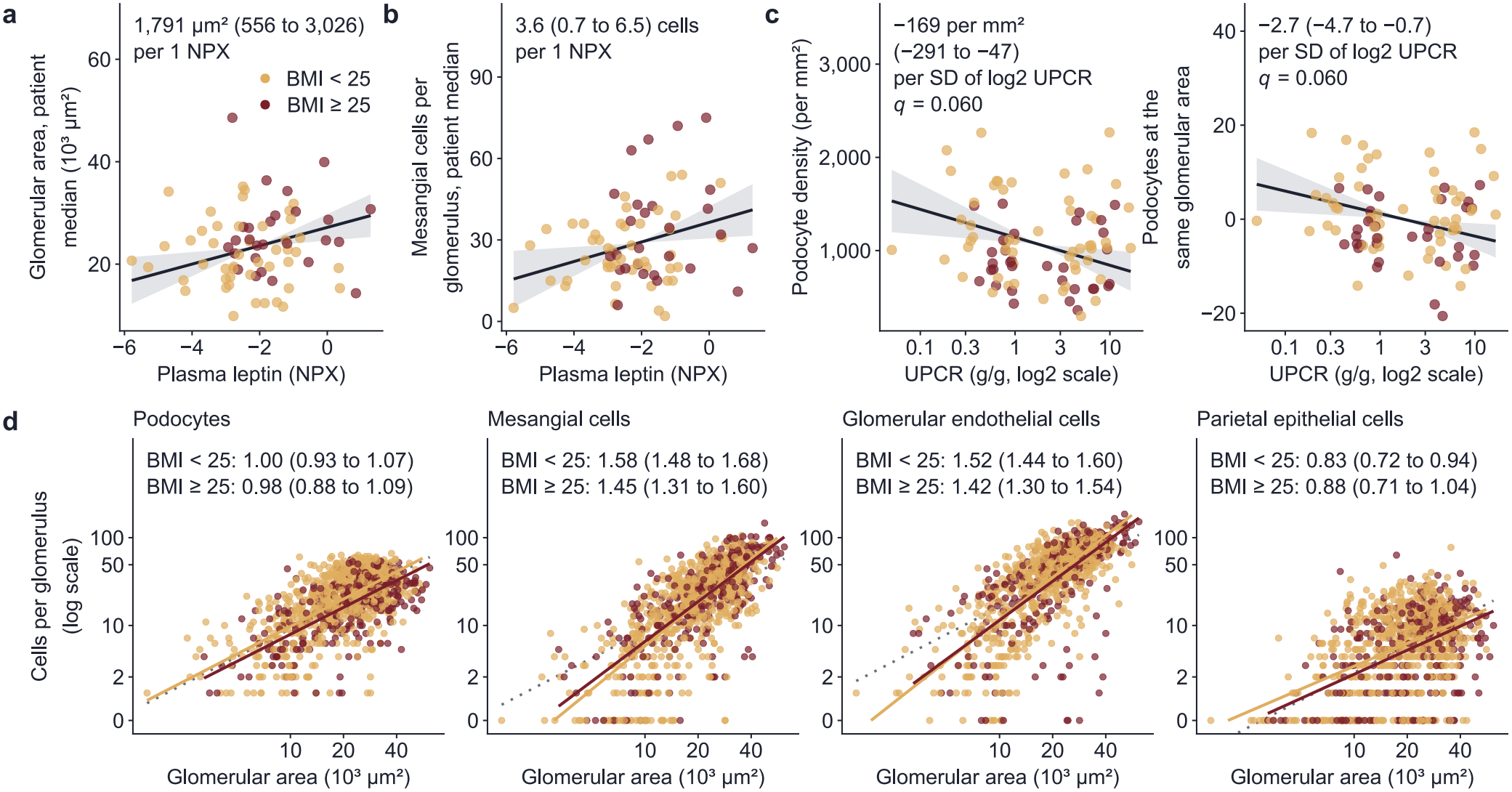
Glomerular size, plasma leptin and podocyte number. **a**, **b**, Glomerular area (**a**) and mesangial cells per glomerulus (**b**) against plasma leptin in the 73 patients with plasma collected at biopsy; points, patient medians; line and band, slope per 1 NPX of the mixed model of glomerular profiles and 95% confidence interval; printed, estimate (95% confidence interval). **c**, Podocyte density and podocytes per glomerulus at the same glomerular area against the urinary protein-to-creatinine ratio (log_2_); points, patients; line and band, slope per SD and 95% confidence interval; printed, estimate (95% confidence interval) and *q*. **d**, Podocytes, mesangial cells, glomerular endothelial cells and parietal epithelial cells per glomerulus against glomerular area (log scales; cell numbers plotted as log(n + 1)) for each glomerular profile; solid lines, slopes in patients with a BMI below 25 and of 25 kg/m^2^ or more; dotted line, slope of 1 (cell number in proportion to area); printed, slopes (95% confidence interval). Point color, BMI below 25 and of 25 kg/m^2^ or more. BMI, body mass index; NPX, normalized protein expression; UPCR, urinary protein-to-creatinine ratio.

### 3.4 Transcripts of podocytes and mesangial cells

We then examined the transcripts of glomerular cells (Figure 3a, Supplementary Table S6). Podocytes of patients with a higher BMI expressed more *CXCL12* (0.40 log_2_ per 5 kg/m²; 0.22 to 0.58), a chemokine secreted by podocytes, and more *NPR3* (0.32; 0.17 to 0.46), the clearance receptor of natriuretic peptides (Figure 3b). Mesangial cells expressed more *CCN4*, a matricellular protein.

**Figure 3.**
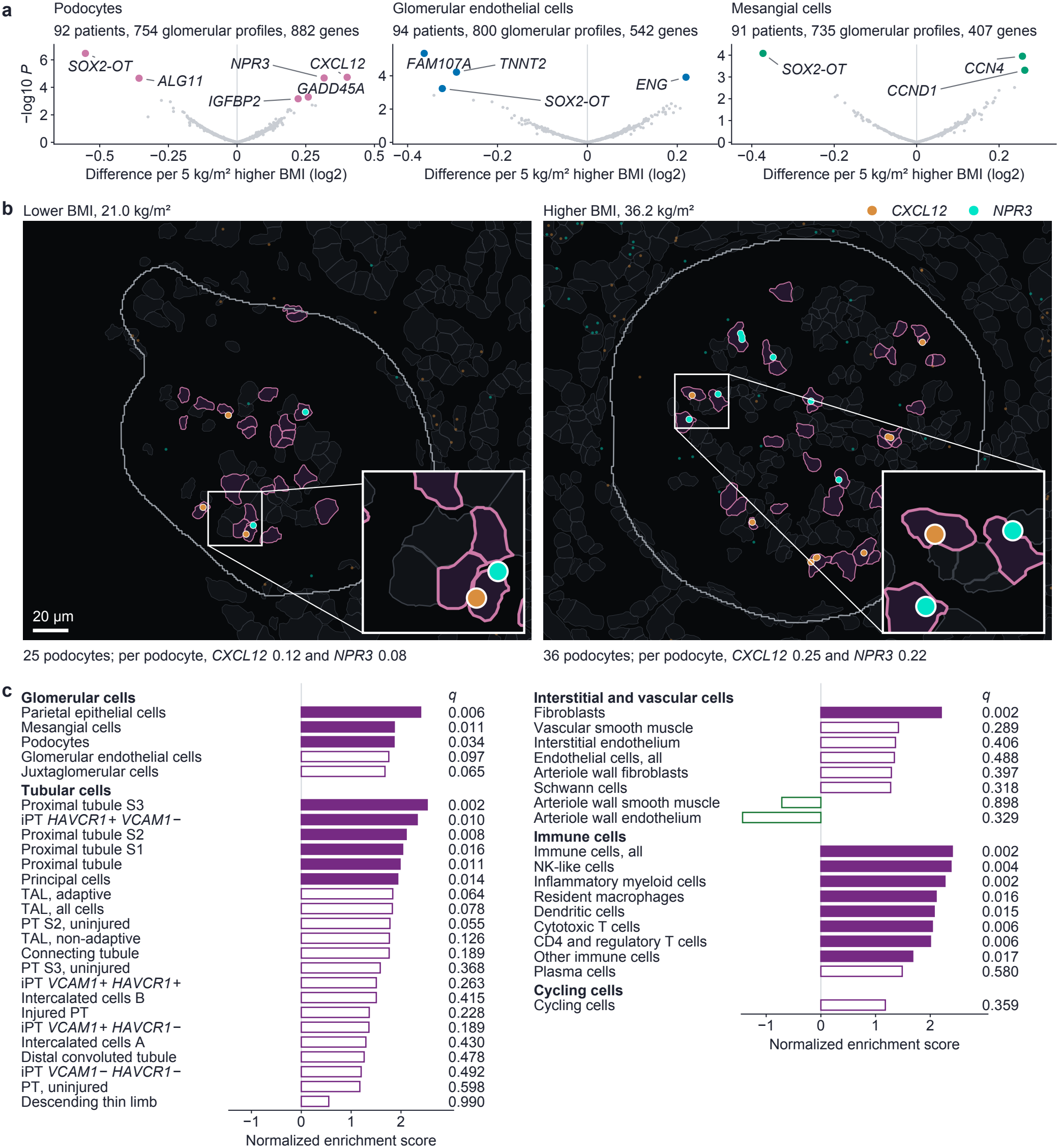
Transcripts of glomerular cells and matrix transcripts across cell types according to body mass index. **a**, Difference of each gene per 5 kg/m^2^ against −log_10_ *P* in models of glomerular profiles for podocytes, glomerular endothelial cells and mesangial cells; named and in color, genes with *q* < 0.1; above each panel, patients, glomerular profiles and genes tested. **b**, Transcripts of *CXCL12* and *NPR3* in a glomerulus of a patient with a lower and a patient with a higher BMI; podocytes outlined in color, periodic acid–Schiff outline in gray, other cells in dark gray; transcripts in podocytes large with a white rim, other transcripts small and faint; insets, threefold enlargement of the boxed square; below each image, the podocytes of the glomerulus and their *CXCL12* and *NPR3* transcripts per podocyte. Scale bar, 20 µm. **c**, Normalized enrichment score of the Hallmark epithelial–mesenchymal transition gene set among the genes of each cell type and state ranked by their difference per 5 kg/m^2^; bars, purple for a set higher and green for a set lower with BMI, filled for *q* < 0.05; right, *q*; patients per cell type in Supplementary Table S7. BMI, body mass index; iPT, injured proximal tubule; PT, proximal tubule; TAL, thick ascending limb.

### 3.5 Matrix transcripts in glomerular and tubulointerstitial cells and a narrower arteriolar lumen

Among the genes of each cell type ranked by their difference with BMI, the Hallmark epithelial–mesenchymal transition gene set, which consists largely of extracellular matrix genes, was enriched among the genes higher with BMI in 18 of 44 cell types and states, among them podocytes, mesangial cells, fibroblasts and proximal tubular cells, and was led by *VIM*, *FLNA*, *BGN* and *THY1* (Figure 3c, Supplementary Table S7). Matrix gene transcripts were higher with BMI in glomerular and tubulointerstitial cells alike.

The lumen of arterioles away from the glomerular hilum was narrower in patients with a higher BMI (−1.82 µm per 5 kg/m²; −3.29 to −0.36; 1,514 arterioles of 86 patients), also with a history of hypertension in the model, whereas the thickness of the wall did not differ (Supplementary Figure S3, Supplementary Table S7).

### 3.6 More collagen VI in the glomerular proteome

In the glomerular proteome of 309 patients, 31 of 2,103 proteins were higher and 14 lower with BMI at *P* < 0.01, and 12 had a false discovery rate below 0.1, among them all three chains of collagen VI (Figure 4a, Supplementary Table S8). The collagen VI measure was 0.24 SD higher per 5 kg/m² (0.13 to 0.34; Figure 4b). Tenascin-C and TGFBI, a matrix protein induced by TGF-β, were also higher at *P* < 0.01 and formed one group of known interactions with collagen VI, the collagen receptor subunit ITGA1 and fibrinogen (Figure 4c). In single-nucleus data, the collagen VI chains, tenascin-C and TGFBI were expressed most in mural cells, mesangial cells and fibroblasts, which suggests that they originate from the mesangium and the vessel wall. Core matrisome proteins, extracellular matrix glycoproteins and collagens were enriched among the proteins higher with BMI (Figure 4d), and the epithelial–mesenchymal transition gene set had the same direction (*q* = 0.054; Supplementary Table S7), so matrix genes were higher at the protein level in the glomerulus as well as at the transcript level.

**Figure 4.**
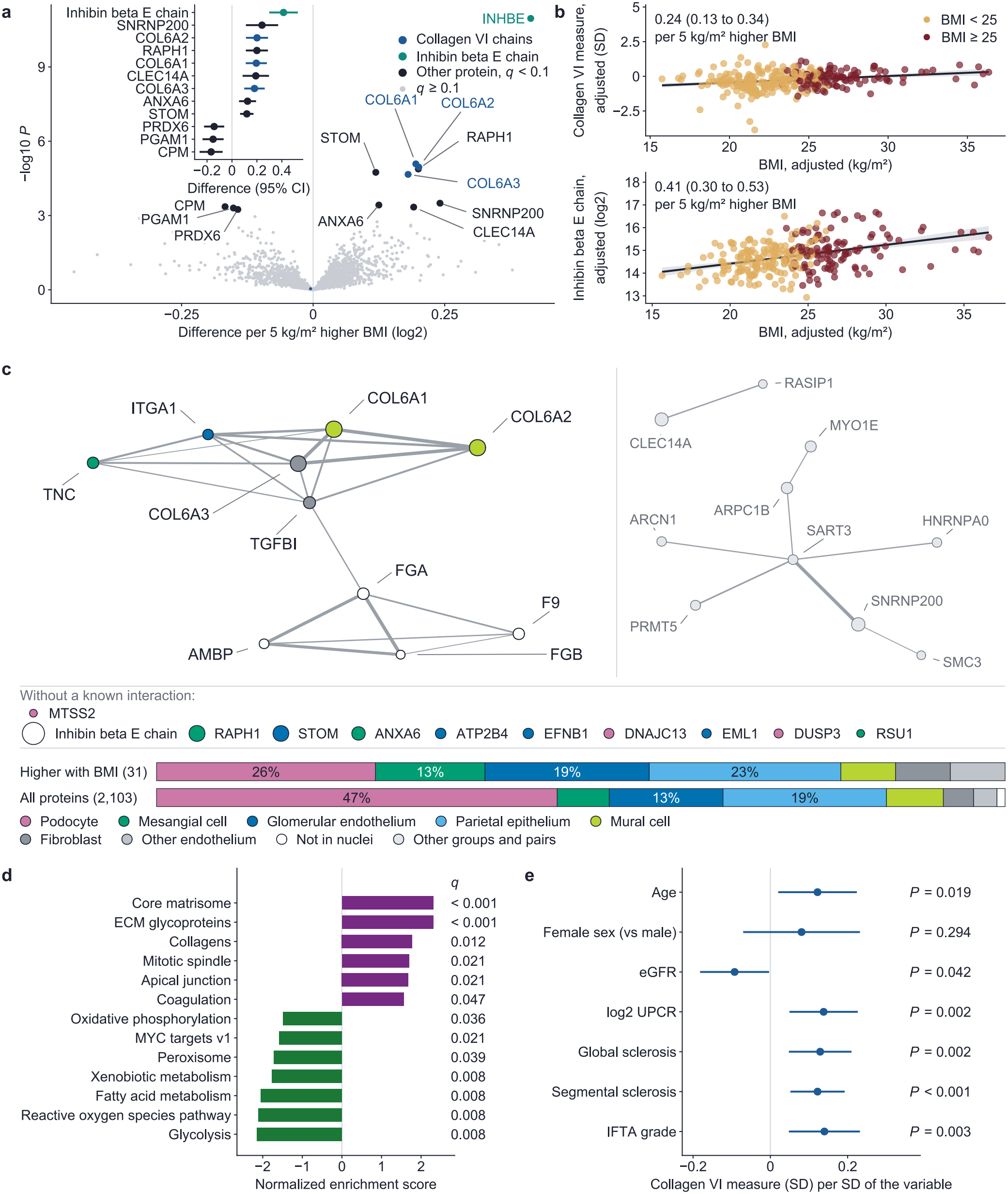
Glomerular proteome according to body mass index. **a**, Difference of each protein per 5 kg/m^2^ (log_2_ abundance) against −log_10_ *P* in all patients; named, proteins with *q* < 0.1, with their estimates and 95% confidence intervals in the inset. **b**, Collagen VI measure and inhibin beta E chain against BMI adjusted for the covariates of the model; line and band, slope and 95% confidence interval; point color, BMI below 25 and of 25 kg/m^2^ or more. **c**, Known interactions among the 31 proteins higher with BMI at *P* < 0.01; node color, cell type with the highest expression in single-nucleus data, white for proteins whose gene was detected in fewer than 1% of the nuclei of every cell type, gray for the proteins of the other groups and pairs; node size, −log_10_ *P*; line width, STRING score; below, proteins without a known interaction, and the share of each cell type of highest expression among the 31 proteins and among all 2,103 proteins (every protein assigned to the cell type of highest detection, also when detected in fewer than 1% of nuclei; white, genes absent from the single-nucleus atlas). **d**, Gene sets enriched among the proteins higher and lower with BMI; bars, normalized enrichment score (purple, higher with BMI; green, lower); right, *q*. **e**, Difference in the collagen VI measure per SD of clinical and pathology variables (female against male for sex), with 95% confidence interval and P. BMI, body mass index; ECM, extracellular matrix; eGFR, estimated glomerular filtration rate; IFTA, interstitial fibrosis and tubular atrophy; UPCR, urinary protein-to-creatinine ratio.

Collagen VI was higher in patients with more glomerulosclerosis and interstitial fibrosis (Figure 4e), but its difference with BMI was unchanged with these in the model (0.22 SD; 0.10 to 0.33; 251 patients; Supplementary Results). Collagen VI was related to BMI apart from chronic damage, as was tenascin-C (Supplementary Table S5). The collagen VI α3 chain was also higher with BMI in plasma (Supplementary Table S9). The largest difference in the glomerular proteome was the inhibin beta E chain (0.41 log_2_ per 5 kg/m²; 0.30 to 0.53), a subunit of the hepatokine activin E. Glomerular inhibin beta E was also higher in patients with more plasma inhibin beta C, a hepatokine of the same family (0.44 log_2_ per 1 NPX; 0.15 to 0.73; 67 patients).

### 3.7 Living donor controls

We then examined which of these differences accompany BMI in kidneys without kidney disease, in the living donor controls (Supplementary Table S1, Supplementary Figure S4). The estimates for glomerular size, the arteriolar lumen and glomerular collagen VI had the same direction as in the patients (collagen VI 0.14 SD; −0.17 to 0.45), and the slopes of glomerular size and collagen VI did not differ from those of the patients (*P* = 0.76 and 0.49). In contrast, the proportions of podocytes and mesangial cells did not differ with BMI in controls, and podocyte density and podocyte *CXCL12* had the opposite direction.

### 3.8 Glomerular collagen VI and the kidney outcome

Among 286 patients with the glomerular proteome and follow-up (50 events), the hazard ratio of the kidney outcome per SD of the collagen VI measure was 1.49 (1.06 to 2.10; *P* = 0.021), and 1.41 to 1.56 in the sensitivity analyses (Figure 5b, Supplementary Table S10). The outcome occurred in 11 of 96, 18 of 95 and 21 of 95 patients of the lowest, middle and highest third of the collagen VI measure (log-rank *P* = 0.143; Figure 5a). A complement protein group led by C6 had a similar hazard ratio (1.63; 1.11 to 2.40). During a median follow-up of 7.7 years, 86 of 407 patients reached the kidney outcome, and BMI itself was not associated with the outcome (hazard ratio per 5 kg/m² 0.94; 0.69 to 1.29).

**Figure 5.**
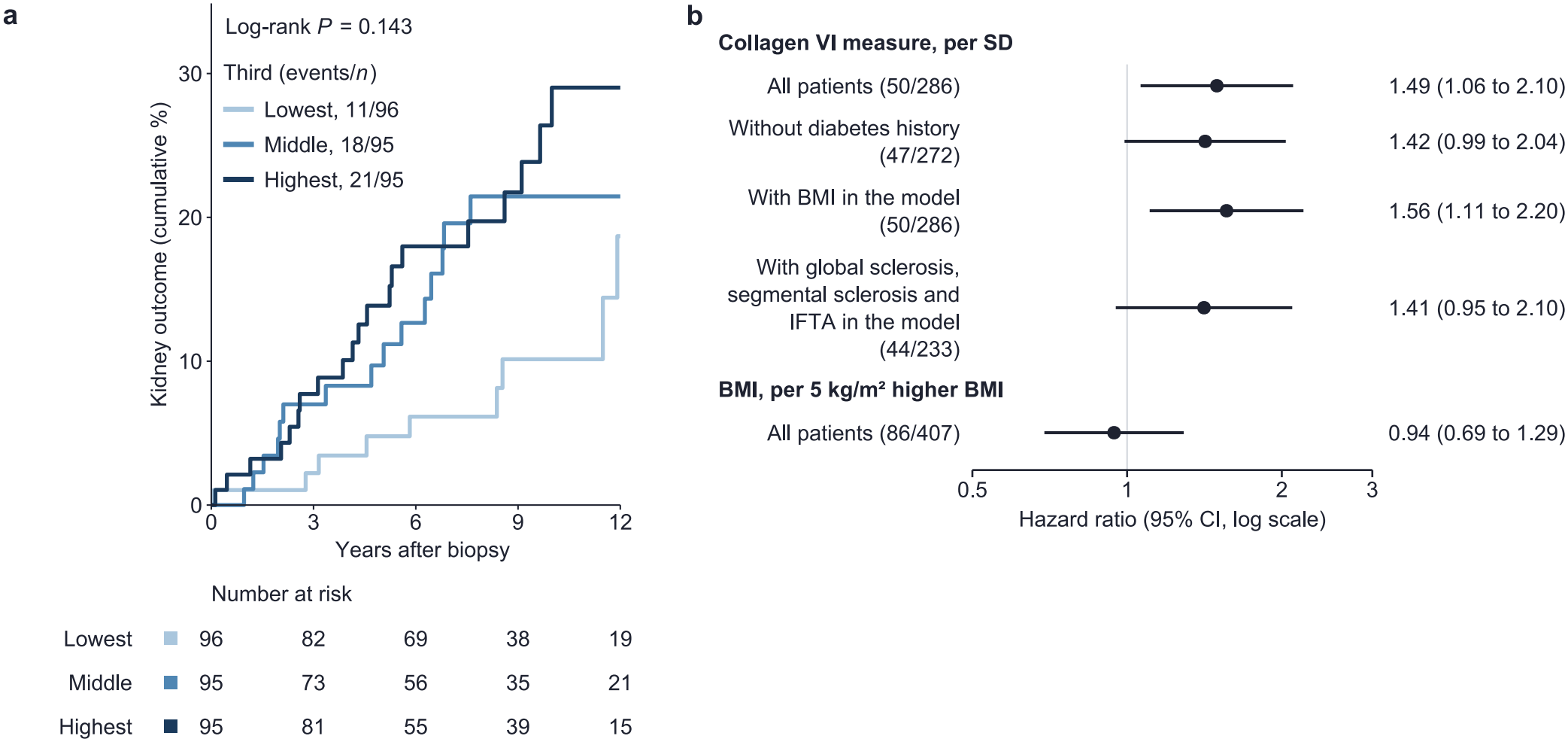
Glomerular collagen VI and the kidney outcome. **a**, Cumulative incidence of the kidney outcome by thirds of the collagen VI measure, with the log-rank *P*, events and patients of each third and the number at risk. **b**, Hazard ratios (95% confidence interval) of the collagen VI measure per SD in all patients, in patients without a history of diabetes, with BMI in the model, and with global sclerosis, segmental sclerosis and interstitial fibrosis and tubular atrophy in the model, and of BMI per 5 kg/m^2^ in all patients; events/patients in parentheses. BMI, body mass index; IFTA, interstitial fibrosis and tubular atrophy.

## 4 Discussion

In non-diabetic glomerular disease, a higher BMI was accompanied by two kinds of glomerular change. Glomeruli were larger, and mesangial cells formed a larger and podocytes a smaller part of the glomerular cells, most in IgA nephropathy. More glomerular collagen VI, with an estimate of the same direction in living donor controls, was associated with the kidney outcome. The first shares glomerular enlargement with obesity-related glomerulopathy, and the second links body mass to the glomerular matrix and to the course of the disease.

These changes were found in non-diabetic glomerular disease, most of which was primary glomerulonephritis. In a randomized trial of 26 overweight patients with IgA nephropathy on maximal tolerated renin–angiotensin system blockade, six months of weight reduction lowered proteinuria [33], and semaglutide improved kidney outcomes in people with overweight or obesity without diabetes [7]. These findings support the management of obesity in patients with glomerular disease, and are in line with a potential benefit of weight-lowering agents in kidney disease of non-metabolic cause.

Glomeruli were larger and had fewer podocytes for their size with a higher BMI, with estimates of the same direction in both diagnostic groups (Supplementary Table S2), a pattern that resembles obesity-related glomerulopathy [3] and the larger glomeruli of living kidney donors with a higher BMI [6]. Glomerular area was also larger with higher plasma leptin, which relates glomerular size to body fat rather than to body weight alone. The increase in mesangial cells was clearest in IgA nephropathy: glomeruli had more mesangial cells, even at the same glomerular area, whereas the number of podocytes did not differ, so the smaller proportion of podocytes came from more mesangial cells rather than from fewer podocytes. BMI was likewise associated with mesangial matrix expansion in 537 Korean patients with IgA nephropathy [34], so in this disease the mesangium, where IgA is deposited, appears to be the glomerular compartment that changes most with body mass. Podocyte density was also lower with more proteinuria, as podocyte loss parallels the severity of IgA nephropathy [35].

Podocytes secrete CXCL12, which in mice keeps podocyte progenitors among parietal epithelial cells quiescent and limits the replacement of lost podocytes [36]; more *CXCL12* in the podocytes of patients with a higher BMI may restrain replacement where the proportion of podocytes is smaller. NPR3 clears natriuretic peptides and is abundant in podocytes [37], and in obesity adipocytes express relatively more of this receptor [38]; more *NPR3* in podocytes would likewise lower natriuretic peptide signaling in the glomerulus.

Collagen VI is a component of the glomerular matrix [39] that accumulates in diabetic glomerulosclerosis [40]. In adipose tissue, collagen VI is more abundant in obese mice [12], its α3 chain transcript is higher with a higher BMI in people [13], and its fragment endotrophin promotes fibrosis and metabolic dysfunction [41]; endotrophin has also been linked to kidney fibrosis in mice [42] and to the progression of chronic kidney disease [43]. In our patients, collagen VI was higher together with tenascin-C and TGFBI, a protein induced by TGF-β, and the differences in collagen VI and tenascin-C remained with glomerulosclerosis and interstitial fibrosis taken into account. BMI itself was not associated with the kidney outcome. In a Korean cohort of 14,492 kidney biopsies, obesity, defined as a BMI of 30 kg/m² or more, was associated with end-stage kidney disease in IgA nephropathy [44]. Glomerular collagen VI was associated with the outcome, also with BMI in the model, which gives a reason to measure collagen VI fragments such as endotrophin in the urine or plasma of these patients.

The largest difference in the glomerular proteome, the inhibin beta E chain, is a product of the liver. This chain forms activin E, a hepatokine of the TGF-β family, and carriers of loss-of-function variants of *INHBE* have a lower waist-to-hip ratio adjusted for BMI [45]. *INHBE* is expressed almost only in hepatocytes, more so in steatosis [46], and its transcript was scarcely detected in the nuclei of glomerular cells (Figure 4c), so the protein most likely reaches glomeruli from the circulation, in line with its association with plasma inhibin beta C. The glomerular proteome thus also reflects the hepatic response to adiposity.

This study has several limitations. All patients were Korean. BMI includes fluid in patients with nephrotic syndrome and does not measure body composition. Glomerular area and cell numbers were measured on two-dimensional profiles of 87 patients. Patients with focal segmental glomerulosclerosis were not included. The glomerular proteome and the spatial data were both available in 52 patients. The living donor controls were few, with a narrower range of BMI.

## 5 Conclusion

In non-diabetic glomerular disease, a higher BMI was accompanied by larger glomeruli, more mesangial cells relative to podocytes, most in IgA nephropathy, and more glomerular collagen VI. Glomerular collagen VI was associated with a worse kidney outcome independently of BMI and may identify the patients in whom the glomerular matrix has changed with body mass.

## Supporting information

Supplementary Material (Methods, Results, Figures S1-S4, Tables S1-S10)

## Data availability

Summary statistics at the level of proteins, genes, cell types and diagnoses are provided in the Supplementary Tables. Individual-level spatial transcriptomic, proteomic, plasma and clinical data are not publicly available because they were generated from biopsy tissue and plasma collected under consent for research in Korea. De-identified data can be shared through a collaboration agreement with the KORNERSTONE investigators, subject to approval by the Institutional Review Board and the Biobank of Seoul National University Hospital; requests should be addressed to the corresponding authors. Individual-level spatial transcriptomic data will be deposited in the Korea BioData Station (K-BDS) under controlled access.

## Code availability

The analysis code is available from the corresponding authors on request. Xenium images were processed with Xenium Analyzer software 4.0.1.4 and Xenium Onboard Analysis 4.0.1.0, and mass spectra were searched in Spectronaut (Biognosys). Glomeruli were segmented with the published Glo-In-One checkpoints in PyTorch 2.15.0. Analyses used Python 3.14.6 (NumPy 2.5.4, pandas 3.1.1, SciPy 1.18.1, statsmodels 0.15.0, scikit-learn 1.9.1), R 4.6.0 (limma 3.68.3, edgeR 4.10.1) and a C++ implementation of the simple algorithm of fgsea.

## Additional information

### Author contributions

S.G.H., S.P. and D.K.K. conceived the study. S.P. and D.K.K. provided the KORNERSTONE samples and clinical data and supervised the work. H.-B.P. and G.P. performed laser microdissection and mass spectrometry, and D.H. supervised the proteomic analysis. H.K. and H.J.K. generated the spatial transcriptomic data, M.K., Y.S. and Y.-G.K. performed image registration and segmentation of the periodic acid–Schiff images, and J.H.J. and J.S.L. generated and processed the single-nucleus RNA-sequencing data. D.K. performed cell-type annotation of the spatial transcriptomic data. J.-I.O. contributed to the clinical data. J.H.K., A.K., J.L., M.W.K., H.L., S.S.H., Y.K., J.K., J.H.L., J.P.L., J.I.P., J.T.P., J.N.A. and K.-C.M. contributed to patient enrollment and the collection of samples and clinical and pathology data. S.G.H. and J.L. curated the data. S.G.H. performed the analyses and prepared the figures, and J.L. validated the analyses against the source data. S.G.H., J.L. and S.P. wrote the manuscript, and J.L. revised it. S.G.H. and J.L. contributed equally to this work. All authors reviewed and approved the final version.

## Acknowledgements and funding.

The biospecimens and data used for this study were provided by the Biobank of Seoul National University Hospital, a member of the Korea Biobank Network, and by the Korea National Institute of Health (KNIH) research project (project No. KBN5_A03). This research was supported by the Bio & Medical Technology Development Program of the National Research Foundation of Korea (NRF), funded by the Korean government (MSIT) (grant No. RS-2026-25518860), and by a National Research Foundation of Korea (NRF) grant funded by the Korean government (MSIT) (grant No. RS-2024-00345867). This research was also supported by a grant of the Korea Health Technology R&D Project through the Korea Health Industry Development Institute (KHIDI), funded by the Ministry of Health & Welfare, Republic of Korea (grant No. RS-2025-25459535).

