## Supplementary Material (Methods, Results, Figures S1-S4, Tables S1-S10) for "Glomerular alterations according to body mass index in non-diabetic glomerular disease"

### Supplementary Methods

#### Experimental methods

*Single-cell-level spatial transcriptomics.* The spatial data are those of the KORNERSTONE Xenium atlas, whose generation was first described in our previous report [S1]. Sections of 5 µm of the formalin-fixed paraffin-embedded biopsy blocks were mounted on Xenium slides, deparaffinized and decrosslinked, and processed by Xenium Prime probe hybridization, ligation, rolling-circle amplification, fluorescent labeling and automated imaging [S2]. The panel comprised the 5,001 genes of the Human 5K Pan-Tissue and Pathways panel and 100 custom add-on probes for kidney genes, 5,101 genes in all. Sections were imaged with 0.2125-µm pixels and a 3-µm z-step and processed by the onboard analysis of the instrument. Cells were segmented by the morphology-guided segmentation of the instrument with the Xenium Multi-Tissue Stain, which combines stain-defined cell boundaries, cell interiors and nuclear expansion, and transcripts with a quality score of at least 20 were assigned to the segmented cells. Cells with fewer than 10 assigned transcripts were removed. Cell types were annotated in the atlas by graph clustering of a 50-dimensional latent representation of the transcripts, and the 24 kidney cell types were named by their marker genes with the labels of the Kidney Precision Medicine Project atlas [S3].

*Glomerular proteomics.* Glomeruli were collected by laser microdissection from sections of the biopsy blocks and analyzed by liquid chromatography–tandem mass spectrometry in eight batches by the proteomics laboratory of the resource. Protein groups were quantified as the protein group quantity without cross-run normalization. Protein groups of the contaminant database and the indexed retention time peptides were removed, the quantities were $\log_2$-transformed, and each run was normalized to the median of its $\log_2$ quantities, with the sample medians taken over the proteins detected in at least 90% of the runs and added back to the global median.

*Plasma proteomics.* Plasma of the biorepository was collected in EDTA tubes in the morning after a fast of at least 8 hours, centrifuged at 2,500 rpm for 10 minutes at 4 °C, aliquoted and stored at −80 °C; samples with visible hemolysis were excluded, as described previously [S4]. Proteins were measured with the Olink Explore HT panel [S5], a proximity extension assay in which a pair of oligonucleotide-labeled antibodies binds each target protein and the hybridized, extended oligonucleotides are amplified and read out by next-generation sequencing. Samples were measured on 96-well plates with negative, extension and inter-plate control wells, and measurements of separate deliveries were combined by bridge normalization on samples measured in both [S4]. Values are normalized protein expression (NPX) units, $\log_2$-transformed and normalized with the extension and inter-plate controls. For each patient, the first measurement of plasma collected at biopsy, within 7 days of the biopsy (the nearest sample when there were several), was used.

#### Patients and body mass index

Patients of the KORNERSTONE resource with a biopsy diagnosis of IgA nephropathy, minimal change disease or membranous nephropathy entered the analyses; patients with focal segmental glomerulosclerosis were not included (Methods). Height and weight came from the clinical records of the patient: the record nearest the biopsy within 90 days before or after it that contained a height of 120 to 220 cm and a weight of 25 to 250 kg in the same entry was used, and BMI was the weight in kg divided by the square of the height in m. Of the 525 patients, 524 had such a record from the day of the biopsy and one from 4 days after it. Living donor controls, analyzed apart from the patients, are described below (Living donor controls).

BMI entered the models in five codings. The primary coding was BMI per 5 $kg/m^2$, the BMI divided by 5. Obesity was a BMI of 25 $kg/m^2$ or more [S6]. BMI was also coded in three bands (below 23, 23 to 24.9 and 25 $kg/m^2$ or more) and entered as a trend per band; a BMI of 25 $kg/m^2$ or more was also compared with a BMI below 23 $kg/m^2$, with the middle band left out. For the comparison of the highest with the lowest third, the cut points were the 1/3 and 2/3 quantiles of BMI (linear interpolation) among the patients of each analysis set; a patient was in the lowest third at or below the first cut point and in the highest third above the second. Plasma leptin per 1 NPX, in patients with plasma within 7 days of the biopsy, was the sixth coding of adiposity. The kidney outcome was analyzed in every coding of BMI except the thirds.

The history of diabetes and of hypertension was the value of the case report form at the time of biopsy. For 106 of the 525 patients this field was empty. For them, the history-taking record of the clinical database (recorded as present or absent) nearest the biopsy within 365 days was used, records marked as verified before the others; this supplied the history for 98 patients, all from records of the day of the biopsy. For the other 8, the history came from the clinical data warehouse of the hospital on the day of the biopsy: diabetes when codes E10 to E14 of the International Classification of Diseases, 10th revision, were recorded on at least two dates up to the biopsy, when a glucose-lowering drug other than a sodium–glucose cotransporter 2 inhibitor alone covered the day of the biopsy (these inhibitors are also prescribed for kidney disease), or when HbA1c was 6.5% or more from 90 days before to 7 days after it, and hypertension when codes I10 to I15 were recorded on at least two dates up to the biopsy. Patients whose history of diabetes was recorded as absent formed the groups without a history of diabetes. Patient groups were the three diseases together (all patients) and IgA nephropathy alone, each also without the patients with a history of diabetes, and, for the estimates by diagnosis, minimal change disease and membranous nephropathy together; diagnosis entered as a categorical covariate whenever a group included more than one diagnosis.

#### Kidney function, proteinuria and pathology

The urinary protein-to-creatinine ratio (UPCR, g/g) entered models on the $\log_2$ scale, with values below 0.01 g/g set to 0.01. The global sclerosis percentage and the interstitial fibrosis and tubular atrophy grade (0 to 2) were taken from the pathology report, and the segmental sclerosis percentage from the record of the biopsy whose glomeruli were microdissected. eGFR was calculated from serum creatinine with the 2021 CKD-EPI creatinine equation [S7].

The laboratory record after the biopsy reported eGFR by the 2009 CKD-EPI equation or, for earlier values, by the four-variable MDRD equation. The creatinine behind each reported value was recovered at the age and sex of the patient: for the 2009 CKD-EPI equation as the creatinine that returns the reported value (bisection between 0.05 and 40 mg/dL), and for the MDRD equation by solving the four-variable equation with the constant of 175 for creatinine, the age at the draw being the age at biopsy plus the time since the biopsy, in completed years. One creatinine value per day was retained (the median of the day, values from the 2009 equation taken first), converted with the 2021 CKD-EPI equation, and values above 180 $mL/min/1.73\ m^2$ were set aside. The baseline eGFR was the eGFR at biopsy, or, when it was missing, the median of the series from 30 days before to 14 days after the biopsy.

#### Kidney outcome

A 40% decline in eGFR was dated at the first day, from day 90 after the biopsy, of a run of consecutive values below 60% of the baseline eGFR that lasted at least 28 days. Kidney failure was the earliest of four dates: a run of values below 15 mL/min/1.73 $m^2$ from day 90 that lasted at least 28 days (dated at its start); a run below 15 that lasted at least 14 days and was followed within 30 days by a value above the baseline eGFR, the course of a kidney transplant after kidney failure; a run below 15 of at least 7 days at the end of the record; and the start of maintenance dialysis or kidney transplantation recorded after the biopsy (hemodialysis recorded as temporary was not counted). The composite kidney outcome was the earlier of the 40% decline and kidney failure [S8]. Follow-up ended at the earlier of the two events or, without an event, at the day of the last eGFR value, and was counted in years (days divided by 365.25); patients with a follow-up time above zero were analyzed.

#### Data available

Single-cell-level spatial transcriptomics came from the 154 participants of the KORNERSTONE Xenium atlas (5,228,305 cells), one section of each participant (the first of two sections for four participants, and both imaged regions of the slide of one living donor control), with the cell types of the atlas annotated according to the Kidney Precision Medicine Project labels [S3]; 95 patients of the study had a section, and 87 had a periodic acid–Schiff (PAS) image of the same section registered to the transcript coordinates. Glomerular proteomics came from the first laser-microdissection profile of each biopsy; kidney-allograft biopsies of patients and repeated acquisitions of the same biopsy were not used, which left 600 profiles, 309 of them from patients of the study and 56 from biopsies of donor kidneys (50 zero-time biopsies, one of them of a deceased donor kidney, and 6 biopsies taken 9 or 11 days after transplantation). Plasma proteins were the first Olink Explore HT measurement [S5] of plasma collected within 7 days of the biopsy (267 patients).

#### Glomerular profiles and cell counts

Glomeruli were detected and outlined on the PAS image of each registered section with Glo-In-One [S9], with the checkpoints and settings of its authors: circles were detected on tiles of 512 pixels at the third level of the image pyramid (stride 256 pixels) over the area of the cells of the section, overlapping circles were merged (intersection over union 0.35), and each circle with a score above 0.05 that the lesion classifier did not class as non-glomerular was outlined, Bowman's capsule included, by the segmentation model on the same crop. The classifier also classes each glomerulus as normal or as an obsolescent, solidified or disappearing globally sclerosed glomerulus. Every cell whose centroid, mapped to the PAS image by the affine registration of the section (for 21 sections, the registration estimated by correlating the nuclear density of the whole section with the PAS image), lay inside an outline was assigned to that glomerulus (a cell inside two outlines to the one whose boundary was farther from it), and the outline area was the area of the outline polygon. Glomerular endothelial cells were the endothelial cells inside an outline; because they were identified by their position rather than by a glomerular label of their own, they were not included in the proportions. Immune cells inside an outline were the immune, B, plasma and mast cells. The analyses used the 988 profiles with at least one podocyte of the 87 patients with a registered PAS image (median 10 profiles per patient; range 1 to 34), 93 of them classed as globally sclerosed. For each profile, the density of a cell type was its number of cells per $mm^2$ of outline, and the proportion of podocytes, mesangial cells or parietal epithelial cells was the number of cells of that type as a percentage of the sum of the three types, computed in profiles with at least five of them.

#### Models of glomerular measures

A measure of each glomerular profile was analyzed with a linear mixed model with a random intercept for the patient, the BMI coding, age, sex, eGFR and, in pooled groups, indicators of diagnosis as fixed effects and, in the models with glomerular area, the outline area of the profile per 1,000 $µm^2$. Models were fitted by restricted maximum likelihood (limited-memory BFGS, then Powell's method when the first did not converge), and intervals and $P$ values are Wald intervals and tests on the normal distribution; a model needed at least 8 patients and 12 profiles. Patient-level values (the median of a measure over a patient's profiles) were analyzed by least squares with the same covariates and heteroskedasticity-consistent (HC3) standard errors [S10], or HC1 when a patient had a leverage of 1, with intervals and $P$ values on the $t$ distribution with $n - k$ degrees of freedom, $k$ being the number of coefficients. Plasma leptin (NPX) entered these models as the exposure with indicators of the assay plate added to the covariates, in patients with plasma within 7 days of the biopsy. Estimates by diagnosis were from the same models in IgA nephropathy alone and in minimal change disease and membranous nephropathy together, and the $P$ for a different slope in IgA nephropathy was that of the product of BMI and an indicator of IgA nephropathy added to the model of all patients (Supplementary Table S2C).

For the largest profile, the profile of largest outline area among the profiles of each patient (profiles with a PAS outline and at least one podocyte) was analyzed by least squares with the number of these profiles of the patient (median 10; range 1 to 34) added to the covariates, because the largest of more profiles tends to be larger. For the comparison of glomerular measures with clinical measures (87 patients), podocyte density and mesangial cells per glomerulus were the medians of the patient's profiles, and podocytes at the same glomerular area were the random intercept of the patient (its best linear unbiased prediction) in a mixed model of the number of podocytes of each profile on the outline area per 1,000 $µm^2$ with no other term. Each of the three measures was analyzed by least squares on one clinical variable at a time ($\log_2$ UPCR, eGFR, the global sclerosis percentage and the interstitial fibrosis and tubular atrophy grade), per SD of the variable among the patients of the model, with age, sex and diagnosis as covariates and HC3 standard errors; the false discovery rate was controlled over the 12 tests (Supplementary Table S3).

The relation of cell number to glomerular size was modeled for each cell type by a mixed model of the log of the number of cells of the type plus one in each profile on the log of its outline area, with one slope for patients with and one for patients without obesity, an indicator of obesity, age, sex, eGFR and diagnosis as fixed effects and a random intercept for the patient; a slope of 1 means a constant density, and the $P$ value of the difference between the two slopes came from the same model written with the log area and its product with the indicator of obesity.

#### Arterioles

Arterioles were the vascular profiles of the PAS segmentation of the same sections classed as arterioles, with a ratio of lumen to outer diameter of at least 0.2, at most two tubular cells inside the contour, no overlap with a glomerular outline and an outer diameter of at most 100 µm (1,575 arterioles of 86 patients). Lumen and outer diameters were the diameters of circles of the same area as the lumen and the outer contour, and the wall thickness was half the difference between the outer and the lumen diameter. An arteriole lay at the hilum when it was within 20 µm of a glomerulus and within 20 µm of renin-associated mural cells; the other 1,514 arterioles lay away from the hilum. Profiles cut by the edge of a segmentation image tile (44 arterioles, 42 of them away from the hilum) were retained in the models. Lumen diameter, outer diameter and wall thickness were analyzed per arteriole with the mixed model of the glomerular measures (random intercept for the patient; age, sex, eGFR and diagnosis as covariates), and the lumen diameter also with the outer diameter as a covariate and, for arterioles away from the hilum, with the history of hypertension at biopsy (present or absent) as a covariate; the false discovery rate was controlled over the three diameter models of one set of arterioles.

#### Transcripts of cell types

For each of the four glomerular cell types, the genes detected (at least one transcript) in at least 5% of its cells, counted over the cells of all 154 participants together, were retained. The counts of the retained genes were summed over the cells of the type in each glomerular profile with at least five such cells (PAS outlines and, in sections without a PAS image, glomeruli built from the cells by density-based clustering, DBSCAN, with a radius of 40 µm and at least 10 neighboring cells, of the podocytes, mesangial cells and parietal epithelial cells of the section, each cluster taken as the convex hull of its cells), and the library size and the trimmed mean of M values normalization factor [S11] of each profile were computed over the retained genes only. The log counts per million were given precision weights by voom [S12] and fitted gene by gene with the covariates of the glomerular models by weighted least squares in limma [S13], with a correlation between the profiles of a patient estimated as the consensus correlation of all genes [S14] once from a first voom fit and once more after a second voom fit that used it, and with the residual variances moderated by empirical Bayes with the robust hyperparameters of Phipson and colleagues [S15]; the false discovery rate was controlled over the retained genes of one model. Models with fewer than 8 patients were not fitted. For each cell type, a gene was concordant across the six codings of adiposity (BMI per 5 $kg/m^2$, obesity, trend per BMI band, a BMI of 25 $kg/m^2$ or more against below 23 $kg/m^2$, highest against lowest third, and plasma leptin per 1 NPX) when it had a nominal $P$ below 0.05 in the same direction for at least four of them, in all patients, in the models of glomerular profiles without glomerular area.

The cell types and states of the whole section (Supplementary Table S7A) were analyzed per patient in the same way: the counts of the genes detected in at least 5% of the cells of each (counted as for the glomerular cell types) were summed over its cells in each patient with at least 20 such cells and fitted gene by gene by limma-voom with age, sex, eGFR and diagnosis as covariates, without a correlation term; models with fewer than 8 patients were not fitted. Besides the cell types of the atlas, the groups were the proximal tubular segments S1 to S3, the proximal tubule without its injured cells, the injured proximal tubular cells divided by their own transcripts into cells with at least one transcript of *VCAM1* and none of *HAVCR1*, the reverse, both and neither, the adaptive and the other thick ascending limb cells, the endothelial cells outside arteriole walls, the endothelial cells, smooth muscle cells and fibroblasts of the arteriole walls, and immune subtypes.

#### Gene set enrichment and protein networks

Preranked enrichment [S16] used the moderated $t$ statistics of the retained genes, or the $t$ statistics of the glomerular proteins, as ranks, with the enrichment score of the weighted running sum. The null distribution of each set size came from 10,000 random gene sets of that size drawn from the same list (the simple algorithm of fgsea [S17]); the $P$ value was the proportion of random scores of the same sign at least as extreme (with one added to numerator and denominator), the normalized enrichment score the score divided by the mean random score of the same sign, and the false discovery rate was controlled within a list and collection. The leading edge of a set was its genes from the end of the ranked list where the enrichment lies (the top for a positive, the bottom for a negative score) to the peak of the running sum, of which the first 15 in rank order are reported. Gene sets with 15 to 500 genes among the ranked genes were tested, from the Hallmark collection of MSigDB 2026.2 [S18] and, for the glomerular proteome, the divisions and categories of the matrisome database [S19]. Protein networks of the proteins with a nominal $P$ below 0.01 in each direction were taken from STRING version 12 at a combined score of at least 0.4 [S20].

#### Glomerular proteome

Of the normalized $\log_2$ quantities (Experimental methods), the protein groups detected in at least 70% of the runs of at least one diagnostic group were retained; only groups whose leading sequences came from the human database were used, and missing values were not imputed. For each patient group, proteins quantified in at least half of its profiles (2,103 in the 309 patients of the three diseases) were analyzed one at a time: the $\log_2$ abundance of each protein was fitted on the exposure with age, sex, eGFR, indicators of the eight mass spectrometry batches and, in pooled groups, indicators of diagnosis as covariates, by least squares with HC3 standard errors over the profiles in which the protein was quantified (at least five more profiles than coefficients); the false discovery rate was controlled within a patient group and BMI coding. The collagen VI measure was the mean of the standardized $\log_2$ abundances of the chains COL6A1, COL6A2 and COL6A3 quantified in a profile (at least two of the three), each chain standardized by its mean and standard deviation over the 600 profiles; its unit is the standard deviation of a single chain. The collagen VI measure and the inhibin beta E chain were related to BMI and to each clinical and pathology variable with the same model, the variable itself left out of the covariates. Global sclerosis, segmental sclerosis and the interstitial fibrosis and tubular atrophy grade were added to the BMI models of the collagen VI measure, the inhibin beta E chain, tenascin-C and TGFBI one at a time and together, each beside the model without them in the same patients.

The cell origin of a protein was taken from the single-nucleus atlas of the resource (125 samples): among podocytes, mesangial cells, glomerular endothelial cells, parietal epithelial cells, fibroblasts, mural cells (vascular smooth muscle cells and pericytes) and other endothelial cells, the cell type with the largest proportion of nuclei detecting the gene of the protein (the first gene of a protein group); genes absent from the atlas were left without a cell type.

Groups of co-varying proteins were found by weighted correlation network analysis [S21] in all 600 profiles, the biopsies of donor kidneys included, over the 2,101 proteins quantified in at least half of them. Each protein was first replaced by its residual from a least-squares fit on the batch indicators plus its mean. The signed adjacency was computed from the Pearson correlation over profiles with both values (at least 30) and the topological overlap from the adjacency [S21], with a soft-threshold power of 7, the smallest power from 1 to 20 at which the $\log_{10}$ frequency of connectivity in ten equal-width bins fell with the $\log_{10}$ connectivity with a signed $R^2$ of at least 0.8. The average-linkage tree of one minus the topological overlap was cut by the hybrid dynamic tree cut [S22] with a minimum group size of 20, and proteins left over were assigned to the group of smallest mean dissimilarity when that mean lay below the cut height. Groups were merged when their scores correlated above 0.75, and 10 groups remained. The score of a group was its first principal component, computed from the standardized, batch-adjusted abundances of its members with missing values filled by the imputation of the proteomics laboratory (a score needs a value for every member; single proteins were analyzed without imputation), signed to correlate positively with the mean member abundance and standardized over the 600 profiles; group scores were analyzed with the model of single proteins. The collagen VI measure was related to the kidney outcome, and the inhibin beta E chain and the scores of the 10 groups were analyzed for comparison.

#### Plasma proteins

Each of the 5,401 assays (normalized protein expression, NPX) was analyzed against BMI by least squares with HC3 standard errors, with age, sex, eGFR, diagnosis and indicators of the assay plate as covariates, in assays with at least five more patients than coefficients; the false discovery rate was controlled over the assays of one patient group and BMI coding. The glomerular inhibin beta E chain, which has no assay on the panel, was related to plasma inhibin beta C, a hepatokine of the same family, by least squares with HC3 standard errors (HC1 when a patient had a leverage of 1) with age, sex, eGFR, the mass spectrometry batch, the plate and diagnosis as covariates, in the patients with both measurements.

#### Survival models

The composite kidney outcome was analyzed by Cox proportional hazards regression [S23] with age, sex, eGFR and $\log_2$ UPCR as covariates and, in groups with more than one diagnosis, a separate baseline hazard for each diagnosis, with Efron's handling of ties [S24], solved by Newton–Raphson with Wald intervals. Models with fewer than 10 events, or with a BMI group of five or fewer patients, were not fitted. Proteome measures entered per standard deviation, computed among all patients of the group with the measure and the covariates, followed or not, and in further models global sclerosis, segmental sclerosis and the interstitial fibrosis and tubular atrophy grade were added one at a time and together, each beside the base model fitted on the same patients. In one further model, BMI per 5 $kg/m^2$ was added to the model of the collagen VI measure in all patients. Within thirds of the collagen VI measure (cut at the 1/3 and 2/3 quantiles among the followed patients), the cumulative incidence was one minus the Kaplan–Meier estimate [S25], with log–log intervals of Greenwood's variance; deaths without kidney failure were censored. The three thirds were compared by the log-rank test [S26].

#### Living donor controls

The living donor controls were 56 living kidney donors whose zero-time biopsies were taken at the donor operation: the 24 donors of the spatial transcriptomic resource and the 49 living donors of the zero-time biopsies of the proteomic series, 17 of them among the 24. For the 24 donors of the spatial resource, height and weight were measured on admission for donation, the day before the operation, and BMI was weight divided by the square of height. This BMI was used for every one of them, also for three controls whose earlier records showed a loss of 3.4 to 4.2 kg in the 98 to 196 days before donation. Age was the completed years at donation, or, for one control whose birth date was recorded to the month and who was operated in the birth month, the age recorded on the day of donation; sex was that of the donor records, and eGFR was calculated with the 2021 CKD-EPI creatinine equation from the creatinine measured before donation at that age and sex. Glomerular profiles (24 controls, 384 profiles) and arterioles away from the glomerular hilum (23 controls, 307 arterioles) were measured as in the patients. For 17 of the 24 donors of the spatial resource, the glomerular proteome came from the zero-time biopsy of the same transplantation in the proteomic series (matched by the recipient and the date of transplantation). For the other 32 controls with the glomerular proteome, BMI, sex and age came from the donor records of the proteomic series (height and weight recorded for the donation), and eGFR was calculated in the same way from the creatinine measured before donation. The zero-time biopsy of one deceased donor kidney and the biopsies of that series taken 9 or 11 days after transplantation were not used. Models of the controls had age, sex and eGFR as covariates, with the mass spectrometry batch for the proteome and the number of profiles for the largest profile. For the analysis of controls and patients together, the controls were added to the patients as one more level of the diagnosis term, and the difference between the slope of controls and that of patients was the coefficient of the product of BMI and an indicator of controls in the same model. Transcripts of podocytes, glomerular endothelial cells and mesangial cells of the controls were analyzed per glomerular profile with the limma-voom model of the patients, with BMI, age, sex and eGFR.

#### Multiple testing

False discovery rates are Benjamini–Hochberg $q$ values [S27] within the family stated for each analysis; for the glomerular measures a family was one analysis (counts and densities, or size) within a patient group, BMI coding, model level and adjustment for glomerular area.

### Supplementary Results

*Collagen VI and chronic damage.* The collagen VI measure was higher in patients with more global and segmental glomerulosclerosis, more interstitial fibrosis and tubular atrophy, a higher urinary protein-to-creatinine ratio and a lower eGFR (all $P < 0.05$; Figure 4e). In the 251 patients with all three records, the difference with BMI was 0.22 SD per 5 $kg/m^2$ (0.10 to 0.33) with global sclerosis, segmental sclerosis and interstitial fibrosis and tubular atrophy in the model, and 0.24 SD (0.12 to 0.35) without them. Without patients with a history of diabetes, the difference was 0.23 SD (0.13 to 0.32) (Supplementary Table S4). With the three records in the model, tenascin-C was 0.14 $\log_2$ higher per 5 $kg/m^2$ (0.01 to 0.27; 248 patients) and TGFBI 0.08 $\log_2$ higher (−0.01 to 0.17; 250 patients) (Supplementary Table S5).

*Estimates by diagnosis.* In IgA nephropathy (55 patients with glomerular profiles), the proportion of podocytes was 6.7 percentage points lower per 5 $kg/m^2$ (−11.3 to −2.0) and the proportion of mesangial cells 7.8 percentage points higher (3.1 to 12.6). In minimal change disease and membranous nephropathy (32 patients), the estimates were −3.4 percentage points (−7.5 to 0.7) and 1.0 percentage points (−3.8 to 5.8) ($P$ for a different slope of the proportion of mesangial cells 0.010). In IgA nephropathy, glomeruli had 8.3 more mesangial cells per 5 $kg/m^2$ (1.2 to 15.3), 6.0 more at the same glomerular area (0.7 to 11.3) and 8.1 more per 1 NPX of plasma leptin (4.3 to 12.0). The collagen VI measure was 0.24 SD higher per 5 $kg/m^2$ in IgA nephropathy (0.13 to 0.34; 236 patients) and 0.32 SD (−0.02 to 0.66) in minimal change disease and membranous nephropathy (73 patients; $P$ for a different slope 0.42) (Supplementary Table S2).

*Analyses including focal segmental glomerulosclerosis.* With the 23 patients with focal segmental glomerulosclerosis included, the proportions of podocytes and mesangial cells, glomerular collagen VI and its association with the kidney outcome had estimates of the same direction, and the largest glomerular profile was 2,380 $µm^2$ larger per 5 $kg/m^2$ (−144 to 4,903; Supplementary Table S5E).

**Supplementary Table S1.** Body mass index in living donor controls

*A. Participants*

| Characteristic | Patients with spatial transcriptomics ($n = 95$) | Living donor controls ($n = 24$) | Living donor controls with the glomerular proteome ($n = 49$) |
|---|---|---|---|
| Age, years | 42.0 (33.5, 54.0) | 55.0 (50.0, 58.3) | 50.0 (44.0, 56.0) |
| Female | 42 (44%) | 17 (71%) | 31 (63%) |
| BMI, $kg/m^2$ | 24.0 (22.2, 26.0) | 24.3 (22.7, 26.2) | 25.1 (23.4, 26.3) |
| Range | 18.4 to 36.2 | 18.9 to 27.8 | 16.2 to 30.5 |
| BMI of 25 $kg/m^2$ or more | 36 (38%) | 10 (42%) | 26 (53%) |
| eGFR, mL/min/1.73 $m^2$ | 102.8 (81.1, 111.6) | 102.9 (98.8, 106.0) | 104.6 (99.7, 110.7) |
| UPCR, g/g | 1.99 (0.66, 5.38) | 0.05 (0.03, 0.06) | – |

*B. Measures according to BMI*

| | Patients | | Living donor controls | | Patients and controls | Control minus patient slope | |
|---|---|---|---|---|---|---|---|
| Measure, per 5 $kg/m^2$ | $n$ | Difference (95% CI) | $n$ | Difference (95% CI) | Difference (95% CI) | Difference (95% CI) | $P$ |
| Glomeruli | | | | | | | |
| Largest profile area, $µm^2$ | 87 | 2,936 (523 to 5,348) | 24 | 2,730 (−7,519 to 12,978) | 3,009 (762 to 5,256) | −1,306 (−9,605 to 6,994) | 0.756 |
| Glomerular area, $µm^2$ | 87 | 1,385 (−396 to 3,165) | 24 | 146 (−3,971 to 4,262) | 1,282 (−328 to 2,891) | −1,685 (−6,251 to 2,881) | 0.470 |
| Podocyte density, per $mm^2$ | 87 | −124 (−256 to 8) | 24 | 64 (−168 to 296) | −103 (−220 to 13) | 112 (−223 to 448) | 0.511 |
| Podocytes at the same area | 87 | −2.6 (−5.2 to −0.1) | 24 | 0.5 (−4.0 to 5.1) | −2.3 (−4.5 to −0.002) | 2.0 (−4.5 to 8.5) | 0.555 |
| Mesangial cells per glomerulus | 87 | 4.0 (−0.2 to 8.1) | 24 | −2.6 (−9.0 to 3.8) | 3.0 (−0.6 to 6.5) | −6.5 (−16.9 to 3.9) | 0.219 |
| Proportion of podocytes, percentage points | 87 | −5.0 (−8.1 to −1.9) | 24 | 2.2 (−2.0 to 6.3) | −3.9 (−6.8 to −0.9) | 5.3 (−3.2 to 13.7) | 0.222 |
| Proportion of mesangial cells, percentage points | 87 | 3.8 (0.5 to 7.1) | 24 | −1.4 (−7.1 to 4.2) | 3.0 (0.05 to 5.9) | −3.5 (−13.8 to 6.9) | 0.512 |
| Arterioles away from the hilum | | | | | | | |
| Lumen diameter, µm | 86 | −1.82 (−3.29 to −0.36) | 23 | −2.43 (−8.78 to 3.91) | −1.74 (−3.27 to −0.20) | −0.93 (−5.41 to 3.54) | 0.683 |
| Lumen diameter with outer diameter, µm | 86 | −0.63 (−1.43 to 0.18) | 23 | −0.20 (−2.28 to 1.87) | −0.49 (−1.26 to 0.28) | −0.12 (−2.37 to 2.12) | 0.914 |
| Outer diameter, µm | 86 | −1.98 (−4.66 to 0.70) | 23 | −3.51 (−11.75 to 4.73) | −1.98 (−4.52 to 0.56) | −1.31 (−8.73 to 6.11) | 0.730 |
| Glomerular proteome | | | | | | | |
| Collagen VI measure, SD | 309 | 0.24 (0.13 to 0.34) | 49 | 0.14 (−0.17 to 0.45) | 0.23 (0.14 to 0.32) | −0.08 (−0.32 to 0.16) | 0.495 |
| Inhibin beta E chain, $log_2$ | 283 | 0.41 (0.30 to 0.53) | 44 | 0.34 (−0.05 to 0.73) | 0.41 (0.31 to 0.51) | −0.09 (−0.39 to 0.20) | 0.529 |

*Supplementary Table S1, continued: C. Glomerular genes with $q < 0.1$ in patients*

| | Patients | | Living donor controls | |
|---|---|---|---|---|
| Gene, $\log_2$ per 5 kg/m$^2$ | Difference (95% CI) | *q* | Difference (95% CI) | *P* |
| Podocytes | | | | |
| *SOX2-OT* | −0.55 (−0.76 to −0.34) | <0.001 | −0.97 (−1.29 to −0.65) | <0.001 |
| *ALG11* | −0.36 (−0.52 to −0.19) | 0.005 | −0.37 (−0.69 to −0.05) | 0.024 |
| *CXCL12* | 0.40 (0.22 to 0.58) | 0.005 | −0.31 (−0.76 to 0.13) | 0.162 |
| *NPR3* | 0.32 (0.17 to 0.46) | 0.005 | −0.09 (−0.34 to 0.16) | 0.495 |
| *GADD45A* | 0.26 (0.11 to 0.40) | 0.089 | −0.09 (−0.34 to 0.15) | 0.453 |
| *IGFBP2* | 0.22 (0.09 to 0.35) | 0.100 | −0.16 (−0.41 to 0.10) | 0.231 |
| Glomerular endothelial cells | | | | |
| *FAM107A* | −0.36 (−0.52 to −0.21) | 0.002 | 0.06 (−0.27 to 0.39) | 0.712 |
| *TNNT2* | −0.29 (−0.43 to −0.15) | 0.016 | −0.20 (−0.60 to 0.21) | 0.340 |
| *ENG* | 0.22 (0.11 to 0.33) | 0.022 | 0.15 (−0.05 to 0.34) | 0.137 |
| *SOX2-OT* | −0.32 (−0.51 to −0.14) | 0.079 | −0.90 (−1.20 to −0.59) | <0.001 |
| Mesangial cells | | | | |
| *CCN4* | 0.26 (0.13 to 0.39) | 0.023 | −0.05 (−0.35 to 0.24) | 0.738 |
| *SOX2-OT* | −0.37 (−0.56 to −0.19) | 0.023 | −1.22 (−1.53 to −0.92) | <0.001 |
| *CCND1* | 0.26 (0.12 to 0.41) | 0.066 | −0.26 (−0.59 to 0.07) | 0.126 |

Living donor controls, zero-time biopsies of living kidney donors of the spatial transcriptomic resource; BMI from height and weight measured on admission for donation. Living donor controls with the glomerular proteome, zero-time biopsies of living donor kidneys in the proteomic series, 17 of them from controls of the spatial transcriptomic resource; BMI from height and weight recorded for the donation; –, UPCR recorded only for the 17 controls of the spatial transcriptomic resource. Patients, all patients of the study (in A, the patients with spatial transcriptomics).

A, median (first quartile, third quartile), range, or number (percentage).

B, *n*, participants in the models of glomerular profiles, 87 patients (988 profiles) and 24 controls (384 profiles); arterioles away from the hilum, 86 patients (1,514 arterioles) and 23 controls (307 arterioles); glomerular proteome, 309 patients and 49 controls. Differences per 5 kg/m$^2$ higher BMI from the models of the paper (glomerular profiles and arterioles, mixed models with a random intercept for the participant; largest profile and glomerular proteome, least squares with HC3 errors) with age, sex and eGFR, diagnosis in models of more than one group (the controls as a group of their own in the model of patients and controls), the mass spectrometry batch for the proteome and the number of profiles for the largest profile. Control minus patient slope, the coefficient of the product of BMI and an indicator of controls in the model of patients and controls with that term added.

C, glomerulus-level limma-voom models with a participant block, without glomerular area, on the glomerular profiles of the gene models of the paper (periodic acid–Schiff outlines and, in one control section without a periodic acid–Schiff image, glomeruli built from the cells); genes with $q < 0.1$ in patients; controls: 22 participants, 254, 293 and 262 profiles of podocytes, glomerular endothelial cells and mesangial cells; Spearman correlation of the differences of all genes tested in both, −0.05, 0.15 and 0.05.

BMI, body mass index; CI, confidence interval; eGFR, estimated glomerular filtration rate; UPCR, urinary protein-to-creatinine ratio.

**Supplementary Table S2.** Glomerular measures for the six codings of adiposity, glomerular cells and glomerular size, and estimates by diagnosis

*A. Six codings of adiposity, all patients*

| Measure | BMI<br>per 5 kg/m$^2$<br>($n = 87$) | Obesity,<br>BMI ≥ 25 vs < 25<br>($n = 87$) | BMI band,<br>trend per band<br>($n = 87$) | BMI ≥ 25<br>vs < 23<br>($n = 64$) | Highest vs<br>lowest third<br>($n = 58$) | Plasma leptin,<br>per 1 NPX<br>($n = 73$) |
|---|---:|---:|---:|---:|---:|---:|
| Glomerular area, µm$^2$ | 1,385<br>(−396 to 3,165)<br>$P = 0.127$ | 2,368<br>(−206 to 4,941)<br>$P = 0.071$ | 1,606<br>(154 to 3,058)<br>$P = 0.030$ | 2,889<br>(−383 to 6,161)<br>$P = 0.084$ | 3,853<br>(−96 to 7,803)<br>$P = 0.056$ | 1,791<br>(556 to 3,026)<br>$P = 0.004$ |
| Podocytes per glomerulus | −1.4<br>(−3.5 to 0.8)<br>$P = 0.213$ | −0.9<br>(−4.0 to 2.3)<br>$P = 0.583$ | −0.7<br>(−2.5 to 1.1)<br>$P = 0.428$ | −1.2<br>(−4.8 to 2.4)<br>$P = 0.508$ | −0.7<br>(−4.8 to 3.4)<br>$P = 0.756$ | 1.3<br>(−0.1 to 2.8)<br>$P = 0.061$ |
| Podocyte density, per mm$^2$ | −124<br>(−256 to 8)<br>$P = 0.065$ | −136<br>(−327 to 55)<br>$P = 0.163$ | −114<br>(−221 to −7)<br>$P = 0.037$ | −206<br>(−429 to 17)<br>$P = 0.071$ | −204<br>(−447 to 39)<br>$P = 0.099$ | 0<br>(−91 to 90)<br>$P = 0.992$ |
| Mesangial cells per glomerulus | 4.0<br>(−0.2 to 8.1)<br>$P = 0.062$ | 7.5<br>(2.0 to 13.1)<br>$P = 0.008$ | 4.6<br>(1.2 to 7.9)<br>$P = 0.007$ | 9.7<br>(2.7 to 16.7)<br>$P = 0.007$ | 11.2<br>(3.7 to 18.7)<br>$P = 0.003$ | 3.6<br>(0.7 to 6.5)<br>$P = 0.014$ |
| Proportion of podocytes, percentage points | −5.0<br>(−8.1 to −1.9)<br>$P = 0.002$ | −5.5<br>(−10.1 to −0.9)<br>$P = 0.019$ | −4.2<br>(−6.8 to −1.7)<br>$P = 0.001$ | −8.9<br>(−13.9 to −3.8)<br>$P < 0.001$ | −9.7<br>(−15.7 to −3.8)<br>$P = 0.001$ | −1.1<br>(−3.3 to 1.1)<br>$P = 0.347$ |
| Proportion of mesangial cells, percentage points | 3.8<br>(0.5 to 7.1)<br>$P = 0.022$ | 6.2<br>(1.5 to 11.0)<br>$P = 0.010$ | 4.7<br>(2.1 to 7.4)<br>$P < 0.001$ | 10.2<br>(4.9 to 15.5)<br>$P < 0.001$ | 11.0<br>(5.2 to 16.8)<br>$P < 0.001$ | 0.4<br>(−1.9 to 2.7)<br>$P = 0.730$ |
| Collagen VI measure, SD | 0.24<br>(0.13 to 0.34)<br>$P < 0.001$<br>$n = 309$ | – | 0.21<br>(0.13 to 0.29)<br>$P < 0.001$<br>$n = 309$ | 0.45<br>(0.28 to 0.62)<br>$P < 0.001$<br>$n = 239$ | 0.48<br>(0.28 to 0.68)<br>$P < 0.001$<br>$n = 206$ | – |

*Supplementary Table S2, continued: B. Cells against glomerular area, log scales*

| | BMI below 25 | BMI 25 or more | Difference | |
|---|---|---|---|---|
| Cells | slope (95% CI) | slope (95% CI) | (95% CI) | *P* |
| Podocytes | 1.00 (0.93 to 1.07) | 0.98 (0.88 to 1.09) | −0.02 (−0.14 to 0.11) | 0.793 |
| Mesangial cells | 1.58 (1.48 to 1.68) | 1.45 (1.31 to 1.60) | −0.13 (−0.31 to 0.04) | 0.140 |
| Glomerular endothelial cells | 1.52 (1.44 to 1.60) | 1.42 (1.30 to 1.54) | −0.10 (−0.25 to 0.04) | 0.165 |
| Parietal epithelial cells | 0.83 (0.72 to 0.94) | 0.88 (0.71 to 1.04) | 0.05 (−0.15 to 0.24) | 0.652 |
| Immune cells inside the outline | 0.40 (0.30 to 0.51) | 0.68 (0.52 to 0.83) | 0.27 (0.09 to 0.46) | 0.004 |

*C. Estimates by diagnosis, BMI per 5 $kg/m^2$ (patients with glomerular profiles; with the glomerular proteome)*

| | All patients (87; 309) | | IgA nephropathy (55; 236) | | MCD and MN (32; 73) | | *P*, different |
|---|---|---|---|---|---|---|---|
| Measure | Estimate (95% CI) | *P* | Estimate (95% CI) | *P* | Estimate (95% CI) | *P* | slope |
| Glomerular area, largest profile, $µm^2$ | 2,936 (523 to 5,348) | 0.018 | 2,295 (−1,346 to 5,936) | 0.211 | 2,763 (−522 to 6,048) | 0.096 | 0.545 |
| Glomerular area, all profiles, $µm^2$ | 1,385 (−396 to 3,165) | 0.127 | 1,212 (−1,573 to 3,997) | 0.394 | 726 (−1,776 to 3,228) | 0.569 | 0.352 |
| Podocyte density, per $mm^2$ | −124 (−256 to 8) | 0.065 | −92 (−275 to 91) | 0.323 | −163 (−373 to 46) | 0.126 | 0.987 |
| Podocytes per glomerulus, at the same glomerular area | −2.6 (−5.2 to −0.1) | 0.043 | −1.8 (−5.2 to 1.6) | 0.291 | −3.8 (−8.1 to 0.6) | 0.088 | 0.832 |
| Proportion of podocytes, percentage points | −5.0 (−8.1 to −1.9) | 0.002 | −6.7 (−11.3 to −2.0) | 0.005 | −3.4 (−7.5 to 0.7) | 0.100 | 0.060 |
| Proportion of mesangial cells, percentage points | 3.8 (0.5 to 7.1) | 0.022 | 7.8 (3.1 to 12.6) | 0.001 | 1.0 (−3.8 to 5.8) | 0.674 | 0.010 |
| Mesangial cells per glomerulus | 4.0 (−0.2 to 8.1) | 0.062 | 8.3 (1.2 to 15.3) | 0.021 | −0.2 (−4.5 to 4.1) | 0.929 | 0.015 |
| Collagen VI measure, SD | 0.24 (0.13 to 0.34) | <0.001 | 0.24 (0.13 to 0.34) | <0.001 | 0.32 (−0.02 to 0.66) | 0.066 | 0.421 |

BMI in $kg/m^2$. A, differences from mixed models of glomerular profiles with a random intercept for the patient, as in Table 2 (PAS outlines, profiles with at least one podocyte), with the coding in the column title in place of BMI per 5 $kg/m^2$; bands and thirds as categories against the lowest, bands also as a trend per band; *n*, patients. Leptin, patients with plasma collected within 7 days of the biopsy. Results without patients with a history of diabetes are given in Supplementary Table S4.

B, all patients with a PAS outline (87 patients, 988 profiles with at least one podocyte); mixed model of log(cells + 1) on log glomerular area with a random intercept for the patient, age, sex, eGFR and diagnosis, the slope estimated for patients with a BMI below 25 $kg/m^2$ and of 25 $kg/m^2$ or more and their difference.

C, BMI per 5 $kg/m^2$ in all patients, in IgA nephropathy and in minimal change disease and membranous nephropathy (MCD and MN, with the diagnosis as a covariate), with the models of Table 2 and, for the collagen VI measure, of Supplementary Table S8; *P* for a different slope, the product of BMI and an indicator of IgA nephropathy added to the model of all patients; *n*, patients.

Collagen VI measure in A, glomerular proteome, least squares with age, sex, eGFR, mass spectrometry batch and diagnosis as in Supplementary Table S8; *n*, patients. BMI, body mass index; CI, confidence interval; eGFR, estimated glomerular filtration rate; MCD, minimal change disease; MN, membranous nephropathy; NPX, normalized protein expression; PAS, periodic acid–Schiff.

**Supplementary Table S3.** Glomerular measures and clinical measures

| | | Podocyte density, per $mm^2$ | | Podocytes per glomerulus at the same glomerular area | | Mesangial cells per glomerulus | |
|---|---|---|---|---|---|---|---|
| Clinical measure, per SD | $n$ | Estimate (95% CI) | $q$ | Estimate (95% CI) | $q$ | Estimate (95% CI) | $q$ |
| $\log_2$ UPCR | 87 | −169 (−291 to −47) | 0.060 | −2.7 (−4.7 to −0.7) | 0.060 | 5.8 (0.9 to 10.8) | 0.066 |
| eGFR | 87 | 64 (−36 to 164) | 0.310 | 0.9 (−0.7 to 2.4) | 0.350 | −1.2 (−5.9 to 3.5) | 0.616 |
| Global sclerosis | 66 | −99 (−183 to −15) | 0.066 | −1.3 (−2.5 to 0.01) | 0.090 | −1.7 (−6.5 to 3.0) | 0.517 |
| IFTA grade | 62 | −145 (−278 to −11) | 0.082 | −2.5 (−4.9 to −0.1) | 0.088 | 3.2 (−2.8 to 9.3) | 0.350 |

All patients with glomerular profiles (PAS outlines, at least one podocyte); $n$, patients with the clinical measure. Differences in the glomerular measure per SD of the clinical measure (SD: $\log_2$ UPCR 1.87, eGFR 27.3 mL/min/1.73 $m^2$, global sclerosis 14.6 percentage points, IFTA grade 0.50), by least squares with age, sex and diagnosis and HC3 errors, one clinical measure at a time. Podocyte density and mesangial cells per glomerulus, medians of the patient's profiles; podocytes at the same glomerular area, the random intercept of the patient in a mixed model of podocytes per profile on the outline area. $q$ over the 12 tests. CI, confidence interval; eGFR, estimated glomerular filtration rate; IFTA, interstitial fibrosis and tubular atrophy; PAS, periodic acid–Schiff; UPCR, urinary protein-to-creatinine ratio.

**Supplementary Table S4.** Results after exclusion of patients with a history of diabetes

*A. Glomerular profiles, per 5 kg/m$^2$*

| | All patients | | Without diabetes history | |
|---|---|---|---|---|
| Measure | *n* | Estimate (95% CI) | *n* | Estimate (95% CI) |
| Glomerular area, µm$^2$ | 87 | 1,385 (−396 to 3,165) | 85 | 1,510 (−295 to 3,314) |
| Podocytes per glomerulus | 87 | −1.4 (−3.5 to 0.8) | 85 | −1.0 (−3.1 to 1.0) |
| Podocyte density, per mm$^2$ | 87 | −124 (−256 to 8) | 85 | −112 (−247 to 22) |
| Mesangial cells per glomerulus | 87 | 4.0 (−0.2 to 8.1) | 85 | 3.8 (−0.4 to 8.0) |
| Proportion of podocytes, percentage points | 87 | −5.0 (−8.1 to −1.9) | 85 | −4.7 (−7.8 to −1.5) |
| Proportion of mesangial cells, percentage points | 87 | 3.8 (0.5 to 7.1) | 85 | 3.4 (0.1 to 6.7) |
| Glomerular area per 1 NPX plasma leptin, µm$^2$ | 73 | 1,791 (556 to 3,026) | 73 | 1,791 (556 to 3,026) |

*B. Glomerular proteome, per 5 kg/m$^2$*

| | All patients | | Without diabetes history | |
|---|---|---|---|---|
| Measure | *n* | Estimate (95% CI) | *n* | Estimate (95% CI) |
| Collagen VI measure, SD | 309 | 0.24 (0.13 to 0.34) | 293 | 0.23 (0.13 to 0.32) |
| Inhibin beta E chain, $\log_2$ | 283 | 0.41 (0.30 to 0.53) | 268 | 0.40 (0.28 to 0.52) |
| COL6A1, $\log_2$ | 309 | 0.20 (0.11 to 0.28) | 293 | 0.19 (0.11 to 0.27) |
| COL6A2, $\log_2$ | 309 | 0.20 (0.11 to 0.29) | 293 | 0.19 (0.11 to 0.28) |
| COL6A3, $\log_2$ | 308 | 0.18 (0.10 to 0.26) | 292 | 0.17 (0.09 to 0.25) |
| Basement membrane and matrix proteins, SD | 309 | 0.15 (0.03 to 0.28) | 293 | 0.14 (0.01 to 0.26) |

*C. Plasma proteins, per 5 kg/m$^2$*

| | All patients | | Without diabetes history | |
|---|---|---|---|---|
| Measure | *n* | Estimate (95% CI) | *n* | Estimate (95% CI) |
| LEP, NPX | 267 | 1.04 (0.85 to 1.23) | 246 | 1.02 (0.83 to 1.21) |
| COL6A3, NPX | 267 | 0.11 (0.03 to 0.19) | 246 | 0.09 (0.01 to 0.18) |

*D. Kidney outcome, hazard ratio*

| | All patients | | Without diabetes history | |
|---|---|---|---|---|
| Measure | *n* | Estimate (95% CI) | *n* | Estimate (95% CI) |
| BMI per 5 kg/m$^2$ | 407 | 0.94 (0.69 to 1.29) | 377 | 0.96 (0.70 to 1.32) |
| Collagen VI measure per SD | 286 | 1.49 (1.06 to 2.10) | 272 | 1.42 (0.99 to 2.04) |

All patients, the patients with IgA nephropathy, minimal change disease or membranous nephropathy; without diabetes history, the same patients whose medical history at biopsy records no diabetes. Models as in Table 2 (glomerular profiles; *n*, patients), Supplementary Table S8 (proteome), Supplementary Table S9 (plasma) and Figure 5 (kidney outcome). Leptin row, mixed model of glomerular profiles with plasma leptin per 1 NPX in place of BMI and the assay plate added. BMI, body mass index; CI, confidence interval; eGFR, estimated glomerular filtration rate; NPX, normalized protein expression.

**Supplementary Table S5.** Sensitivity analyses

*A. Proteinuria, serum albumin and glomerular area, BMI per 5 kg/$m^2$*

| | Glomerular profiles | | | | Glomerular proteome | | |
|---|---|---|---|---|---|---|---|
| Analysis | *n* | Podocyte density | Proportion of podocytes | Proportion of mesangial cells | *n* | Collagen VI, SD | Inhibin beta E, $\log_2$ |
| $\log_2$ UPCR as a covariate | 87 | −105 (−236 to 27) | −4.4 (−7.5 to −1.4) | 3.3 (0.1 to 6.6) | 308 | 0.22 (0.12 to 0.32) | 0.42 (0.31 to 0.53) |
| UPCR below 3.5 g/g | 51 | −85 (−268 to 97) | −6.3 (−12.1 to −0.5) | 7.6 (2.9 to 12.3) | 241 | 0.25 (0.14 to 0.35) | 0.45 (0.31 to 0.58) |
| Serum albumin 3.0 g/dL or more | 59 | −125 (−309 to 60) | −6.6 (−11.0 to −2.2) | 7.7 (3.3 to 12.2) | 249 | 0.27 (0.16 to 0.37) | 0.42 (0.29 to 0.56) |
| Glomerular area as a covariate | 87 | −123 (−254 to 8) | −4.5 (−7.5 to −1.6) | 3.0 (0.03 to 5.9) | – | – | – |

*B. Largest glomerular profile of each patient, BMI per 5 kg/$m^2$*

| Analysis | *n* | Podocyte density | Proportion of podocytes | Glomerular area, µ$m^2$ |
|---|---|---|---|---|
| Largest periodic acid–Schiff profile per patient | 87 | −129 (−278 to 20) | −5.2 (−9.5 to −1.0) | 2,936 (523 to 5,348) |
| Largest periodic acid–Schiff profile per patient, without a history of diabetes | 85 | −112 (−261 to 36) | −4.3 (−8.2 to −0.3) | 2,904 (329 to 5,479) |
| Largest periodic acid–Schiff profile per patient, $\log_2$ UPCR as a covariate | 87 | −105 (−250 to 39) | −4.5 (−8.6 to −0.5) | 2,510 (32 to 4,988) |

*C. Glomerular proteome with chronic damage in the model, BMI per 5 kg/$m^2$*

| | Collagen VI, SD | | | Inhibin beta E, $\log_2$ | | |
|---|---|---|---|---|---|---|
| Pathology added | *n* | With pathology | Without, same patients | *n* | With pathology | Without, same patients |
| Global sclerosis | 262 | 0.21 (0.09 to 0.32) | 0.22 (0.10 to 0.33) | 240 | 0.37 (0.25 to 0.49) | 0.38 (0.26 to 0.50) |
| Segmental sclerosis | 299 | 0.23 (0.12 to 0.33) | 0.24 (0.13 to 0.34) | 276 | 0.41 (0.30 to 0.53) | 0.41 (0.30 to 0.53) |
| IFTA grade | 252 | 0.22 (0.11 to 0.34) | 0.23 (0.12 to 0.35) | 231 | 0.40 (0.27 to 0.52) | 0.40 (0.28 to 0.53) |
| All three | 251 | 0.22 (0.10 to 0.33) | 0.24 (0.12 to 0.35) | 231 | 0.39 (0.26 to 0.52) | 0.40 (0.28 to 0.53) |

*D. Tenascin-C and TGFBI with chronic damage in the model, BMI per 5 kg/$m^2$*

| | Tenascin-C, $\log_2$ | | | TGFBI, $\log_2$ | | |
|---|---|---|---|---|---|---|
| Pathology added | *n* | With pathology | Without, same patients | *n* | With pathology | Without, same patients |
| Global sclerosis | 259 | 0.14 (0.01 to 0.27) | 0.15 (0.01 to 0.29) | 261 | 0.09 (0.003 to 0.17) | 0.09 (0.01 to 0.18) |
| Segmental sclerosis | 295 | 0.16 (0.03 to 0.28) | 0.18 (0.06 to 0.30) | 298 | 0.10 (0.03 to 0.18) | 0.12 (0.04 to 0.19) |
| IFTA grade | 249 | 0.16 (0.02 to 0.30) | 0.17 (0.03 to 0.32) | 251 | 0.08 (−0.01 to 0.18) | 0.09 (−0.002 to 0.19) |
| All three | 248 | 0.14 (0.01 to 0.27) | 0.17 (0.02 to 0.31) | 250 | 0.08 (−0.01 to 0.17) | 0.10 (0.001 to 0.19) |

*Supplementary Table S5, continued: E. Analyses including the 23 patients with focal segmental glomerulosclerosis, BMI per 5 kg/$m^2$*

| Measure | *n* or events/*n* | Estimate (95% CI) | *P* |
| --- | ---: | ---: | ---: |
| Glomerular area, largest profile of each patient, $µm^2$ | 91 | 2,380 (−144 to 4,903) | 0.064 |
| Podocyte density, per $mm^2$ | 91 | −96 (−225 to 32) | 0.143 |
| Podocytes per glomerulus, at the same glomerular area | 91 | −2.0 (−4.5 to 0.5) | 0.117 |
| Proportion of podocytes, percentage points | 91 | −4.3 (−7.4 to −1.2) | 0.007 |
| Proportion of mesangial cells, percentage points | 91 | 3.2 (0.05 to 6.4) | 0.047 |
| Collagen VI measure, SD | 314 | 0.24 (0.14 to 0.34) | <0.001 |
| Kidney outcome, hazard ratio of the collagen VI measure per SD | 54/291 | 1.48 (1.06 to 2.08) | 0.022 |
| Kidney outcome, hazard ratio of BMI per 5 kg/$m^2$ | 90/418 | 0.95 (0.70 to 1.29) | 0.756 |

A, C and D, all patients.

A, models of Table 2 (glomerular profiles; podocyte density per $mm^2$, proportions in percentage points) and Supplementary Table S8 (glomerular proteome) with $\log_2$ UPCR added as a covariate, in the patients with a UPCR below 3.5 g/g and in those with a serum albumin of 3.0 g/dL or more, and with the area of the glomerular profile added as a covariate.

B, the profile of largest area of each patient, by least squares with the number of the patient's profiles as a covariate and HC3 errors, in all patients, in the patients without a history of diabetes and in all patients with $\log_2$ UPCR added as a covariate. C and D, global sclerosis, segmental sclerosis and the IFTA grade added to the model one at a time and together, in the patients with these records, beside the model without them in the same patients; D, $\log_2$ abundance of single proteins in the model of Supplementary Table S8.

E, the models of Table 2, of Supplementary Table S8 (collagen VI measure) and of Supplementary Table S10 (kidney outcome) in the 548 patients with IgA nephropathy, minimal change disease, membranous nephropathy or focal segmental glomerulosclerosis.

BMI, body mass index; CI, confidence interval; eGFR, estimated glomerular filtration rate; IFTA, interstitial fibrosis and tubular atrophy; UPCR, urinary protein-to-creatinine ratio.

**Supplementary Table S6.** Genes of glomerular cells according to body mass index

*A. Glomerular cells, glomerular profiles*

| Cell type | Gene | $n$ | $\log_2$ difference (95% CI) | $q$ |
|---|---|---:|---:|---:|
| Glomerular endothelium | *FAM107A* | 94 | −0.36 (−0.52 to −0.21) | 0.002 |
| | *TNNT2* | 94 | −0.29 (−0.43 to −0.15) | 0.016 |
| | *ENG* | 94 | 0.22 (0.11 to 0.33) | 0.022 |
| | *SOX2-OT* | 94 | −0.32 (−0.51 to −0.14) | 0.079 |
| Mesangial | *CCN4* | 91 | 0.26 (0.13 to 0.39) | 0.023 |
| | *SOX2-OT* | 91 | −0.37 (−0.56 to −0.19) | 0.023 |
| | *CCND1* | 91 | 0.26 (0.12 to 0.41) | 0.066 |
| Parietal epithelium | *SOX2-OT* | 88 | −0.48 (−0.68 to −0.29) | 0.002 |
| Podocyte | *SOX2-OT* | 92 | −0.55 (−0.76 to −0.34) | <0.001 |
| | *ALG11* | 92 | −0.36 (−0.52 to −0.19) | 0.005 |
| | *CXCL12* | 92 | 0.40 (0.22 to 0.58) | 0.005 |
| | *NPR3* | 92 | 0.32 (0.17 to 0.46) | 0.005 |
| | *GADD45A* | 92 | 0.26 (0.11 to 0.40) | 0.089 |
| | *IGFBP2* | 92 | 0.22 (0.09 to 0.35) | 0.100 |

All patients. Glomerulus-level models of the transcripts of each cell type in each glomerular profile with a random intercept for the patient, BMI per 5 $kg/m^2$ (genes detected in at least 5% of the cells of the type), adjusted for age, sex, eGFR and diagnosis; $q$ within each cell type; genes with $q$ below 0.1. BMI, body mass index; CI, confidence interval; eGFR, estimated glomerular filtration rate.

**Supplementary Table S7.** Matrix gene set across cell types and arteriolar measurements according to body mass index

*A. Hallmark epithelial–mesenchymal transition gene set, BMI per 5 kg/m$^2$*

| Cell type or state | Patients | Genes ranked | Set genes | NES | *q* | Leading edge, first 15 genes |
|---|---|---|---|---|---|---|
| Glomerular proteome | 309 | 2,103 | 62 | 1.52 | 0.054 | COL6A2, COL6A3, TGFBI, TNC, ITGB1, PDGFRB, FBN1, MFAP5, TPM1, TPM4, FN1, NID2, ITGAV, VIM, CALD1 |
| *Glomerular cells* | | | | | | |
| Parietal epithelial cells | 95 | 966 | 42 | 2.39 | 0.006 | *LOXL1*, *CDH6*, *IL32*, *FLNA*, *SERPINH1*, *TNFRSF11B*, *CCN2*, *ACTA2*, *VIM*, *COL1A1*, *SDC4*, *MMP14*, *SLIT3*, *BGN*, *THY1* |
| Mesangial cells | 95 | 407 | 27 | 1.86 | 0.011 | *VIM*, *BGN*, *POSTN*, *COL1A2*, *FLNA*, *ADAM12*, *COL4A1*, *TNC*, *MMP14*, *COL4A2*, *FN1*, *CD59*, *SERPINH1*, *FSTL1* |
| Podocytes | 94 | 882 | 30 | 1.86 | 0.034 | *IGFBP2*, *FLNA*, *CXCL12*, *VIM*, *GADD45A*, *FSTL1*, *CD59*, *NOTCH2*, *BGN*, *LOX*, *VEGFA*, *ITGB5*, *DST*, *GJA1*, *SDC4* |
| Glomerular endothelial cells | 92 | 542 | 19 | 1.76 | 0.097 | *FLNA*, *BGN*, *COL4A1*, *VIM*, *SERPINH1*, *POSTN*, *TGFBR3*, *IL32*, *IGFBP2*, *COL4A2* |
| Juxtaglomerular cells | 83 | 514 | 25 | 1.68 | 0.065 | *FMOD*, *POSTN*, *SLIT3*, *THBS1*, *FN1*, *FSTL1*, *CD59*, *CXCL12*, *COL1A2*, *CCN2* |
| *Tubular cells* | | | | | | |
| Proximal tubule S3 | 95 | 1,363 | 33 | 2.53 | 0.002 | *CDH2*, *MMP14*, *THY1*, *CXCL12*, *SERPINH1*, *COL4A2*, *IL32*, *ITGB5*, *FLNA*, *ITGAV*, *THBS1*, *ITGB3*, *CCN1*, *COL4A1*, *CDH6* |
| iPT *HAVCR1*+ *VCAM1*− | 85 | 1,868 | 48 | 2.32 | 0.010 | *DST*, *BGN*, *VEGFA*, *MYLK*, *COL1A1*, *THY1*, *CXCL12*, *MMP14*, *FSTL1*, *COL1A2*, *CCN1*, *TFPI2*, *ACTA2*, *SERPINH1*, *ITGAV* |
| Proximal tubule S2 | 84 | 1,729 | 36 | 2.10 | 0.008 | *IL32*, *ITGB3*, *MMP14*, *THY1*, *ACTA2*, *SDC4*, *CCN1*, *VCAM1*, *HTRA1*, *COL4A1*, *VIM*, *DST*, *CDH2*, *THBS1*, *PVR* |
| Proximal tubule S1 | 95 | 726 | 20 | 2.03 | 0.016 | *MMP14*, *CDH2*, *IL32*, *CDH6*, *VIM*, *VCAM1*, *COL4A1*, *THBS1*, *SERPINH1*, *MYLK*, *ITGB3*, *CD59* |
| Proximal tubule | 95 | 938 | 25 | 1.98 | 0.011 | *MMP14*, *CDH2*, *IL32*, *SERPINH1*, *CXCL12*, *VCAM1*, *CDH6*, *VIM*, *THBS1*, *ITGB3*, *ITGB5*, *COL4A1*, *CD59*, *MYLK*, *SDC4* |
| Principal cells | 95 | 1,480 | 22 | 1.93 | 0.014 | *TNFRSF11B*, *ITGB5*, *THBS1*, *SERPINH1*, *CCN1*, *ITGA2*, *LAMC1*, *CD59* |
| TAL, adaptive | 94 | 1,069 | 28 | 1.83 | 0.064 | *MMP14*, *THBS1*, *IGFBP2*, *SFRP1*, *VCAN*, *SERPINH1*, *TNFRSF11B*, *VIM*, *ITGB3*, *MYLK*, *CD59*, *FLNA*, *NOTCH2* |
| TAL, all cells | 95 | 1,145 | 21 | 1.83 | 0.078 | *THBS1*, *IGFBP2*, *FLNA*, *VIM*, *COL4A1*, *MMP14*, *CD59*, *SFRP1*, *FUCA1* |
| PT S2, uninjured | 84 | 1,653 | 33 | 1.78 | 0.055 | *IL32*, *THY1*, *VCAM1*, *ACTA2*, *SDC4*, *DST*, *MMP14*, *HTRA1*, *CDH2*, *CD59*, *COL4A1*, *CDH6*, *THBS1* |
| TAL, non-adaptive | 95 | 1,143 | 21 | 1.77 | 0.126 | *THBS1*, *IGFBP2*, *COL4A1*, *FLNA*, *CD59*, *VIM*, *FUCA1*, *MMP14*, *SFRP1*, *SDC4* |
| Connecting tubule | 95 | 1,314 | 24 | 1.76 | 0.189 | *THBS1*, *CD59*, *VIM*, *FUCA1*, *ITGB5*, *FLNA*, *SFRP1*, *MMP14*, *COL4A1*, *SERPINH1*, *SDC4*, *ITGAV* |
| PT S3, uninjured | 94 | 1,101 | 22 | 1.58 | 0.368 | *SERPINH1*, *CDH2*, *THY1*, *IL32*, *SDC4*, *VIM*, *CDH6*, *DAB2*, *ITGB5*, *THBS1*, *ANPEP* |
| iPT *VCAM1*+ *HAVCR1*+ | 76 | 2,360 | 59 | 1.50 | 0.263 | *COL1A2*, *DST*, *THY1*, *COL1A1*, *MMP14*, *ACTA2*, *CDH2*, *CXCL12*, *ANPEP*, *LOXL1*, *SERPINH1*, *FSTL1*, *VEGFA*, *THBS2*, *CCN1* |

| Cell type or state | Patients | Genes ranked | Set genes | NES | $q$ | Leading edge, first 15 genes |
|---|---:|---:|---:|---:|---:|---|
| Intercalated cells B | 91 | 1,493 | 16 | 1.50 | 0.415 | *PVR*, *ITGA2*, *CD59*, *FLNA*, *ITGB3*, *THBS1*, *SERPINH1*, *ITGAV*, *LAMC1* |
| Injured PT | 94 | 1,565 | 44 | 1.36 | 0.228 | *ACTA2*, *FUCA1*, *MMP14*, *COL1A2*, *CDH2*, *THY1*, *DST*, *ANPEP*, *SERPINH1*, *FSTL1*, *DAB2*, *VEGFA*, *CCN1*, *ITGB5*, *LAMC1* |
| iPT *VCAM1*+ *HAVCR1*− | 91 | 1,707 | 46 | 1.36 | 0.189 | *COL1A2*, *DST*, *MMP14*, *THY1*, *FUCA1*, *ACTA2*, *CDH2*, *CCN1*, *FSTL1*, *COL1A1*, *SERPINH1* |
| Intercalated cells A | 95 | 1,525 | 20 | 1.30 | 0.430 | *FLNA*, *VIM*, *THBS1*, *MMP14*, *ITGB5*, *CD44* |
| Distal convoluted tubule | 95 | 1,184 | 20 | 1.26 | 0.478 | *SFRP1*, *THBS1*, *SERPINH1*, *FLNA*, *CD59*, *COL4A1* |
| iPT *VCAM1*− *HAVCR1*− | 94 | 912 | 33 | 1.20 | 0.492 | *MMP14*, *CCN1*, *THY1*, *CDH2*, *DAB2*, *SERPINH1*, *ANPEP*, *DST*, *ITGAV*, *CDH6*, *SDC4*, *ITGB5*, *MYLK*, *IL32*, *ITGB3* |
| PT, uninjured | 95 | 795 | 16 | 1.17 | 0.598 | *IL32*, *CDH2*, *VIM*, *CD59*, *SDC4*, *SERPINH1* |
| Descending thin limb | 86 | 934 | 29 | 0.55 | 0.990 | *BGN*, *LAMC1*, *TNFRSF11B*, *FSTL1*, *IGFBP2*, *FLNA*, *CCN2* |
| *Interstitial and vascular cells* | | | | | | |
| Fibroblasts | 95 | 362 | 38 | 2.20 | 0.002 | *COL1A1*, *THY1*, *BGN*, *VCAN*, *COL4A1*, *SFRP1*, *FN1*, *COL1A2*, *MMP14*, *COL5A2*, *VIM*, *LOXL1*, *FLNA*, *COL4A2*, *COL5A1* |
| Vascular smooth muscle | 95 | 337 | 24 | 1.42 | 0.289 | *THY1*, *SFRP1*, *BGN*, *COL1A2*, *FSTL1*, *PDGFRB*, *FBLN5*, *SERPINH1*, *CD59* |
| Interstitial endothelium | 95 | 473 | 24 | 1.36 | 0.406 | *BGN*, *THY1*, *COL1A2*, *SFRP1*, *ITGB5*, *COL4A1*, *FLNA*, *SERPINH1*, *COL4A2* |
| Endothelial cells, all | 95 | 479 | 24 | 1.34 | 0.488 | *BGN*, *THY1*, *SFRP1*, *COL1A2*, *COL4A1*, *SERPINH1*, *FLNA*, *ITGB5*, *COL4A2* |
| Arteriole wall fibroblasts | 19 | 382 | 42 | 1.29 | 0.397 | *SFRP1*, *NOTCH2*, *MMP14*, *BGN*, *COL1A1*, *FBLN5*, *CCN2*, *FMOD*, *FLNA*, *FSTL1*, *TNC*, *SNAI2*, *TGFBR3*, *COL1A2*, *FN1* |
| Schwann cells | 82 | 411 | 33 | 1.28 | 0.318 | *BGN*, *NOTCH2*, *COL1A1*, *PDGFRB*, *SFRP1*, *CD59*, *COL4A1*, *ACTA2*, *VIM*, *LRP1*, *CXCL12*, *CCN2*, *COL5A1*, *CD44*, *COL4A2* |
| Arteriole wall smooth muscle | 80 | 490 | 26 | −0.71 | 0.898 | *CXCL12*, *ELN*, *LAMC1*, *COL1A1* |
| Arteriole wall endothelium | 64 | 694 | 32 | −1.43 | 0.329 | *FN1*, *TGM2*, *THBS1*, *CCN2*, *VIM*, *CCN1*, *ACTA2*, *BGN*, *MYLK*, *COL4A1*, *DST*, *ITGB5*, *SERPINE1*, *FBLN2* |
| *Immune cells* | | | | | | |
| Immune cells, all | 95 | 368 | 20 | 2.40 | 0.002 | *SFRP1*, *THY1*, *COL4A1*, *COL1A1*, *BGN*, *CD59*, *THBS1*, *DAB2*, *MYLK*, *LRP1*, *VIM*, *FBLN5*, *FLNA*, *COL1A2* |
| NK-like cells | 80 | 581 | 21 | 2.38 | 0.004 | *BGN*, *SFRP1*, *FBLN5*, *FLNA*, *VCAN*, *COL1A1*, *NOTCH2*, *ACTA2*, *CD59*, *COL4A1*, *COL1A2*, *VIM*, *THBS1*, *MYLK*, *DAB2* |
| Inflammatory myeloid cells | 94 | 420 | 22 | 2.27 | 0.002 | *SFRP1*, *COL1A1*, *MMP14*, *COL1A2*, *THY1*, *BGN*, *FLNA*, *VIM*, *THBS1*, *VCAN*, *DAB2*, *CD59*, *FBLN5*, *NOTCH2* |
| Resident macrophages | 95 | 404 | 24 | 2.11 | 0.016 | *SFRP1*, *THY1*, *COL1A1*, *BGN*, *COL4A1*, *FLNA*, *VIM*, *FSTL1*, *FBLN5*, *MMP14*, *FUCA1*, *COL1A2*, *CD44*, *LRP1*, *PDGFRB* |
| Dendritic cells | 90 | 564 | 20 | 2.07 | 0.015 | *COL4A1*, *THY1*, *SFRP1*, *COL1A1*, *COL1A2*, *BGN*, *LRP1*, *ACTA2*, *FLNA*, *ANPEP* |
| Cytotoxic T cells | 80 | 826 | 22 | 2.04 | 0.006 | *FLNA*, *COL1A2*, *BGN*, *COL4A1*, *FSTL1*, *CD59*, *IL32*, *ACTA2*, *VIM*, *MCM7*, *THY1*, *SFRP1*, *COL1A1*, *CD44* |

| Cell type or state | Patients | Genes ranked | Set genes | NES | *q* | Leading edge, first 15 genes |
|---|---|---|---|---|---|---|
| CD4 and regulatory T cells | 93 | 552 | 17 | 2.00 | 0.006 | *BGN*, *COL1A1*, *COL1A2*, *SFRP1*, *THY1*, *MYLK*, *NOTCH2*, *FLNA*, *CD59*, *ACTA2*, *THBS1*, *VIM*, *FBLN5* |
| Other immune cells | 95 | 140 | 17 | 1.68 | 0.017 | *COL1A1*, *SFRP1*, *THY1*, *BGN*, *VIM*, *FLNA*, *THBS1*, *NOTCH2*, *COL1A2* |
| Plasma cells | 77 | 668 | 15 | 1.49 | 0.580 | *SFRP1*, *MYLK*, *BGN*, *THBS1*, *CD59*, *FBLN5*, *NOTCH2*, *COL1A2*, *VIM*, *DST* |
| *Cycling cells* | | | | | | |
| Cycling cells | 76 | 2,191 | 58 | 1.18 | 0.359 | *DST*, *THY1*, *MMP14*, *VEGFA*, *COL1A1*, *THBS1*, *TNFRSF12A*, *LAMC1*, *TNC*, *ITGB3*, *LOXL1*, *LAMA3*, *CXCL12*, *MYLK*, *ANPEP* |

*B. Arterioles, BMI per 5 kg/m*$^2$

| | All patients | | | | Without diabetes history | | | |
|---|---|---|---|---|---|---|---|---|
| Measure | Patients (arterioles) | Difference (95% CI) | *P* | *q* | Patients (arterioles) | Difference (95% CI) | *P* | *q* |
| *Arterioles away from the hilum* | | | | | | | | |
| Lumen diameter, µm | 86 (1,514) | −1.82 (−3.29 to −0.36) | 0.015 | 0.045 | 84 (1,503) | −1.70 (−3.21 to −0.20) | 0.026 | 0.079 |
| Lumen diameter with history of hypertension, µm | 86 (1,514) | −1.80 (−3.27 to −0.34) | 0.016 | – | – | – | – | – |
| Lumen diameter, round arterioles, µm | 86 (1,365) | −1.96 (−3.48 to −0.44) | 0.012 | – | – | – | – | – |
| Lumen diameter with outer diameter, µm | 86 (1,514) | −0.63 (−1.43 to 0.18) | 0.126 | 0.147 | 84 (1,503) | −0.56 (−1.39 to 0.26) | 0.181 | 0.187 |
| Outer diameter, µm | 86 (1,514) | −1.98 (−4.66 to 0.70) | 0.147 | 0.147 | 84 (1,503) | −1.85 (−4.61 to 0.90) | 0.187 | 0.187 |
| Wall thickness, µm | 86 (1,514) | −0.10 (−0.87 to 0.68) | 0.803 | – | 84 (1,503) | −0.11 (−0.90 to 0.69) | 0.794 | – |

A, preranked enrichment of the Hallmark epithelial–mesenchymal transition set (genes of the set among the ranked genes, set genes) among the genes of each cell type and state ranked by the moderated *t* per 5 kg/m$^2$ higher BMI (patient-level models of single-cell-level spatial transcriptomics, all patients; genes detected in at least 5% of the cells of the type) and among the glomerular proteins ranked by the *t* statistic (first row); *q*, Benjamini–Hochberg over the Hallmark sets of one list; leading edge, the first 15 genes of the set from the end of the ranked list where the enrichment lies (the top for a positive, the bottom for a negative score), in rank order (proteins by gene symbol).

B, differences per 5 kg/m$^2$ higher BMI from mixed models of arterioles in the periodic acid–Schiff images with a random intercept for the patient and age, sex, eGFR and diagnosis as covariates; lumen diameter with outer diameter, the outer diameter added as a covariate; wall thickness, half the difference of outer and lumen diameter; lumen diameter with history of hypertension, the history of hypertension at biopsy (present or absent) added as a covariate, all patients only; round arterioles, arterioles with an outer-contour circularity of 0.6 or more, with the hilum determined with the registration estimated from the nuclear density of the whole section in the 21 sections where it replaced the landmark registration, all patients only.

*q*, Benjamini–Hochberg over the three diameter models of one set of arterioles; –, not in that family or not estimated. Arterioles away from the hilum, arterioles other than those within 20 µm of a glomerulus and of renin-associated mural cells. BMI, body mass index; CI, confidence interval; eGFR, estimated glomerular filtration rate; iPT, injured proximal tubule; NES, normalized enrichment score; PT, proximal tubule; TAL, thick ascending limb.

### **Supplementary Table S8.** Glomerular proteins associated with body mass index

*A. Higher with BMI (31 proteins)*

| | All patients ($n = 309$) | | |
|---|---:|---:|---:|
| Protein | $\log_2$ difference (95% CI) | $P$ | $q$ |
| INHBE | 0.41 (0.30 to 0.53) | <0.001 | <0.001 |
| COL6A1 | 0.20 (0.11 to 0.28) | <0.001 | 0.007 |
| COL6A2 | 0.20 (0.11 to 0.29) | <0.001 | 0.007 |
| RAPH1 | 0.20 (0.11 to 0.29) | <0.001 | 0.007 |
| STOM | 0.12 (0.07 to 0.17) | <0.001 | 0.008 |
| COL6A3 | 0.18 (0.10 to 0.26) | <0.001 | 0.008 |
| SNRNP200 | 0.24 (0.11 to 0.37) | <0.001 | 0.095 |
| ANXA6 | 0.12 (0.06 to 0.19) | <0.001 | 0.095 |
| CLEC14A | 0.19 (0.09 to 0.30) | <0.001 | 0.095 |
| TGFBI | 0.12 (0.05 to 0.20) | 0.002 | 0.250 |
| ARPC1B | 0.08 (0.03 to 0.13) | 0.002 | 0.276 |
| FGA | 0.19 (0.07 to 0.30) | 0.002 | 0.294 |
| TNC | 0.19 (0.06 to 0.31) | 0.003 | 0.294 |
| MYO1E | 0.07 (0.03 to 0.12) | 0.003 | 0.294 |
| F9 | 0.12 (0.04 to 0.20) | 0.003 | 0.294 |
| ATP2B4 | 0.12 (0.04 to 0.19) | 0.004 | 0.360 |
| EFNB1 | 0.31 (0.10 to 0.52) | 0.005 | 0.360 |
| ITGA1 | 0.09 (0.03 to 0.15) | 0.005 | 0.360 |
| PRMT5 | 0.20 (0.06 to 0.34) | 0.005 | 0.369 |
| SART3 | 0.08 (0.02 to 0.13) | 0.006 | 0.369 |
| DNAJC13 | 0.41 (0.12 to 0.71) | 0.006 | 0.369 |
| ARCN1 | 0.12 (0.03 to 0.20) | 0.006 | 0.382 |
| HNRNPA0 | 0.13 (0.04 to 0.22) | 0.006 | 0.382 |
| AMBP | 0.13 (0.04 to 0.22) | 0.007 | 0.382 |
| EML1 | 0.09 (0.02 to 0.16) | 0.007 | 0.398 |
| DUSP3 | 0.15 (0.04 to 0.26) | 0.008 | 0.405 |
| SMC3 | 0.15 (0.04 to 0.26) | 0.008 | 0.405 |
| RASIP1 | 0.08 (0.02 to 0.13) | 0.008 | 0.405 |
| FGB | 0.21 (0.05 to 0.37) | 0.008 | 0.405 |
| RSU1 | 0.07 (0.02 to 0.13) | 0.009 | 0.429 |
| MTSS2 | 0.22 (0.06 to 0.39) | 0.009 | 0.429 |

*Supplementary Table S8, continued: B. Lower with BMI (14 proteins)*

| | All patients ($n = 309$) | | |
|---|---|---|---|
| Protein | $\log_2$ difference (95% CI) | *P* | *q* |
| CPM | −0.17 (−0.26 to −0.07) | <0.001 | 0.095 |
| PGAM1 | −0.15 (−0.24 to −0.07) | <0.001 | 0.095 |
| PRDX6 | −0.14 (−0.22 to −0.06) | <0.001 | 0.100 |
| AHCY | −0.11 (−0.18 to −0.04) | 0.001 | 0.178 |
| EPHX3 | −0.33 (−0.53 to −0.13) | 0.001 | 0.197 |
| PCBD1 | −0.14 (−0.23 to −0.05) | 0.003 | 0.312 |
| DYNLL1 | −0.10 (−0.17 to −0.03) | 0.004 | 0.346 |
| HMGB2 | −0.13 (−0.23 to −0.04) | 0.004 | 0.360 |
| GLO1 | −0.27 (−0.45 to −0.08) | 0.005 | 0.360 |
| ALDH9A1 | −0.08 (−0.13 to −0.02) | 0.005 | 0.360 |
| TSPO | −0.12 (−0.20 to −0.04) | 0.005 | 0.360 |
| SARS1 | −0.12 (−0.21 to −0.04) | 0.006 | 0.382 |
| PSMB4 | −0.12 (−0.20 to −0.03) | 0.007 | 0.395 |
| TPI1 | −0.11 (−0.18 to −0.03) | 0.008 | 0.405 |

Proteins with *P* below 0.01 for BMI per 5 $kg/m^2$ in all patients (IgA nephropathy, minimal change disease, membranous nephropathy), ordered by *P* within each direction.

Differences of $\log_2$ abundance per 5 $kg/m^2$ higher BMI from least squares models with age, sex, eGFR and mass spectrometry batch, with the diagnosis in all patients; *q*, Benjamini–Hochberg over the proteins quantified in at least half of the group's profiles (2,103 in all patients). Proteins by gene symbol. BMI, body mass index; CI, confidence interval; eGFR, estimated glomerular filtration rate.

**Supplementary Table S9.** Plasma proteins associated with body mass index

| Assay | NPX difference (95% CI) | $P$ | $q$ |
|---|---:|---:|---:|
| LEP | 1.04 (0.85 to 1.23) | <0.001 | <0.001 |
| COL6A3 | 0.11 (0.03 to 0.19) | 0.009 | 0.063 |
| GHR | 0.26 (0.19 to 0.33) | <0.001 | <0.001 |
| EGFL6 | 0.56 (0.40 to 0.73) | <0.001 | <0.001 |
| CFH | 0.16 (0.11 to 0.20) | <0.001 | <0.001 |
| FABP4 | 0.39 (0.27 to 0.50) | <0.001 | <0.001 |
| SLITRK1 | −0.21 (−0.27 to −0.14) | <0.001 | <0.001 |
| FURIN | 0.22 (0.15 to 0.29) | <0.001 | <0.001 |
| TNFSF14 | 0.32 (0.22 to 0.42) | <0.001 | <0.001 |
| SHBG | −0.26 (−0.34 to −0.18) | <0.001 | <0.001 |
| APLP1 | −0.24 (−0.32 to −0.17) | <0.001 | <0.001 |
| CFP | 0.14 (0.10 to 0.19) | <0.001 | <0.001 |
| SSC5D | 0.28 (0.19 to 0.37) | <0.001 | <0.001 |
| PRAP1 | 0.27 (0.18 to 0.36) | <0.001 | <0.001 |
| MEGF9 | 0.13 (0.08 to 0.17) | <0.001 | <0.001 |
| LGALS1 | 0.20 (0.13 to 0.26) | <0.001 | <0.001 |
| LDLR | 0.37 (0.25 to 0.50) | <0.001 | <0.001 |
| C-peptide | 0.60 (0.40 to 0.81) | <0.001 | <0.001 |
| CNTN3 | 0.14 (0.09 to 0.19) | <0.001 | <0.001 |
| HGF | 0.22 (0.14 to 0.30) | <0.001 | <0.001 |
| IL1RN | 0.36 (0.23 to 0.49) | <0.001 | <0.001 |
| SERPINE1 | 0.46 (0.30 to 0.62) | <0.001 | <0.001 |
| CD200 | −0.15 (−0.20 to −0.09) | <0.001 | <0.001 |
| C4B | 0.23 (0.15 to 0.31) | <0.001 | <0.001 |
| CSTB | 0.31 (0.19 to 0.42) | <0.001 | <0.001 |
| PRSS53 | −0.21 (−0.29 to −0.13) | <0.001 | <0.001 |
| PON3 | −0.11 (−0.15 to −0.07) | <0.001 | <0.001 |
| RARRES2 | 0.26 (0.16 to 0.35) | <0.001 | <0.001 |
| IGSF9 | 0.43 (0.27 to 0.59) | <0.001 | <0.001 |
| CDHR2 | 0.36 (0.22 to 0.50) | <0.001 | <0.001 |
| CDHR5 | 0.18 (0.11 to 0.25) | <0.001 | <0.001 |
| BCAN | −0.15 (−0.21 to −0.10) | <0.001 | <0.001 |

Plasma proteins of 267 patients with plasma collected within 7 days of the biopsy: leptin and the collagen VI $\alpha$3 chain first, then the 30 other assays with the smallest $P$ (594 of the 5,401 assays have a false discovery rate below 0.05). Differences per 5 $kg/m^2$ higher BMI from least squares models with age, sex, eGFR, diagnosis and plate; $q$, Benjamini–Hochberg over the 5,401 assays. Assays by gene symbol (C-peptide by name). BMI, body mass index; CI, confidence interval; eGFR, estimated glomerular filtration rate; NPX, normalized protein expression.

### **Supplementary Table S10.** Kidney outcome according to body mass index and glomerular proteome measures

*A. Kidney outcome, BMI codings, all patients and without diabetes history*

| | All patients | | Without diabetes history | |
|---|---|---|---|---|
| BMI coding | Events/*n* | HR (95% CI) | Events/*n* | HR (95% CI) |
| Per 5 $kg/m^2$ | 86/407 | 0.94 (0.69 to 1.29) | 78/377 | 0.96 (0.70 to 1.32) |
| Obesity | 86/407 | 1.09 (0.70 to 1.69) | 78/377 | 1.10 (0.69 to 1.75) |
| Band, trend per band | 86/407 | 1.04 (0.81 to 1.33) | 78/377 | 1.03 (0.80 to 1.34) |
| 25 or more against below 23 | 71/321 | 1.13 (0.68 to 1.86) | 66/297 | 1.08 (0.65 to 1.79) |

*B. Kidney outcome, glomerular proteome measures, all patients and without diabetes history*

| | All patients | | | Without diabetes history | | |
|---|---|---|---|---|---|---|
| Measure, per SD | Events/*n* | HR (95% CI) | *P* | Events/*n* | HR (95% CI) | *P* |
| Collagen VI measure | 50/286 | 1.49 (1.06 to 2.10) | 0.021 | 47/272 | 1.42 (0.99 to 2.04) | 0.058 |
| Inhibin beta E chain | 49/266 | 1.08 (0.82 to 1.42) | 0.595 | 46/253 | 1.17 (0.87 to 1.58) | 0.297 |
| *Other proteome measures* | | | | | | |
| TLN1 group | 50/286 | 1.23 (0.80 to 1.88) | 0.354 | 47/272 | 1.14 (0.75 to 1.75) | 0.532 |
| RPS7 group | 50/286 | 0.96 (0.69 to 1.34) | 0.795 | 47/272 | 0.92 (0.66 to 1.29) | 0.645 |
| ACTN4 group | 50/286 | 0.84 (0.63 to 1.12) | 0.228 | 47/272 | 0.81 (0.61 to 1.08) | 0.156 |
| TGM1 group | 50/286 | 0.74 (0.52 to 1.06) | 0.099 | 47/272 | 0.71 (0.50 to 1.02) | 0.062 |
| Basement membrane and matrix group (HSPG2) | 50/286 | 1.60 (1.04 to 2.46) | 0.031 | 47/272 | 1.42 (0.93 to 2.16) | 0.104 |
| AKR1A1 group | 50/286 | 0.88 (0.63 to 1.21) | 0.424 | 47/272 | 0.85 (0.61 to 1.18) | 0.341 |
| ACAT1 group | 50/286 | 1.04 (0.74 to 1.46) | 0.834 | 47/272 | 1.04 (0.73 to 1.49) | 0.812 |
| Immunoglobulin group (IGHG3) | 50/286 | 1.10 (0.79 to 1.53) | 0.587 | 47/272 | 1.02 (0.72 to 1.45) | 0.913 |
| HNRNPC group | 50/286 | 1.03 (0.70 to 1.51) | 0.876 | 47/272 | 1.07 (0.72 to 1.60) | 0.746 |
| Complement group (C6) | 50/286 | 1.63 (1.11 to 2.40) | 0.013 | 47/272 | 1.73 (1.15 to 2.61) | 0.009 |

*C. Kidney outcome with pathology added, all patients*

| Pathology added | Events/*n* | HR with pathology | HR without, same patients |
|---|---|---|---|
| Collagen VI measure | | | |
| Global sclerosis | 45/241 | 1.54 (1.06 to 2.25) | 1.62 (1.12 to 2.34) |
| Segmental sclerosis | 50/277 | 1.44 (1.01 to 2.05) | 1.51 (1.07 to 2.12) |
| IFTA | 44/233 | 1.49 (1.02 to 2.18) | 1.68 (1.16 to 2.44) |
| All three | 44/233 | 1.41 (0.95 to 2.10) | 1.68 (1.16 to 2.44) |

*D. Kidney outcome with the collagen VI measure and BMI in one model, all patients*

| | | Collagen VI measure, per SD | BMI, per 5 $kg/m^2$ |
|---|---|---|---|
| Model | Events/*n* | HR (95% CI) | HR (95% CI) |
| Collagen VI measure and BMI together | 50/286 | 1.56 (1.11 to 2.20) | 0.76 (0.50 to 1.14) |

Kidney outcome, confirmed 40% decline in eGFR or kidney failure; Cox models with Efron ties, adjusted for age, sex, eGFR and $\log_2$ UPCR at biopsy and stratified by diagnosis. Protein groups, weighted correlation network modules of the glomerular proteome named by their most central protein, as eigengenes; Collagen VI measure, the measure identified in the analysis of BMI; the other measures are shown for comparison. C, global sclerosis, segmental sclerosis and IFTA added one at a time and together, in the patients with these records, against the model without them in the same patients. D, BMI per 5 $kg/m^2$ added to the model of the collagen VI measure of B. Without diabetes history, all patients without a history of diabetes. BMI, body mass index; CI, confidence interval; eGFR, estimated glomerular filtration rate; HR, hazard ratio; IFTA, interstitial fibrosis and tubular atrophy; UPCR, urinary protein-to-creatinine ratio.

### Supplementary Figure S1

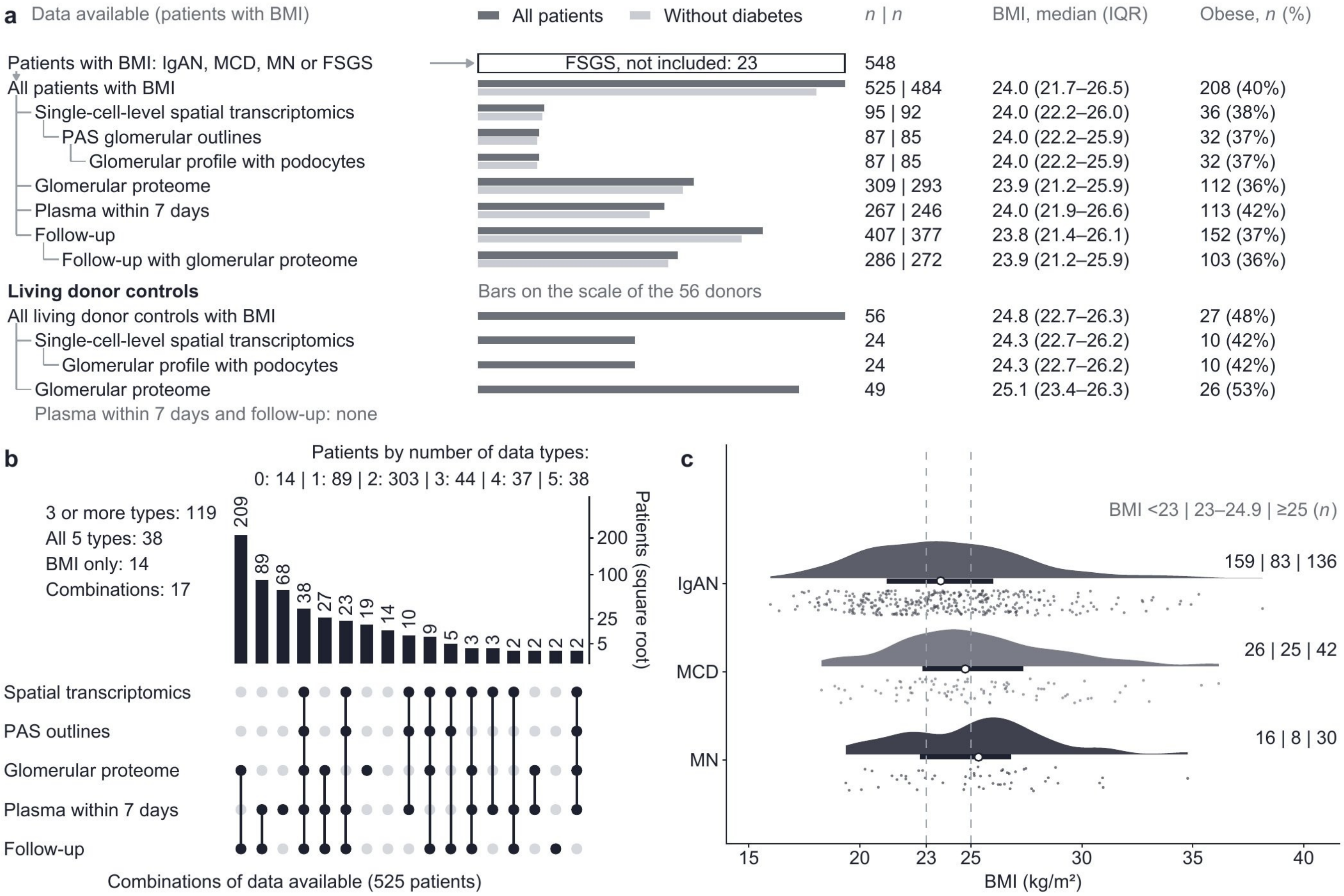


**Patients and data available.** **a**, Patients with BMI and IgA nephropathy, minimal change disease, membranous nephropathy or focal segmental glomerulosclerosis, the patients with focal segmental glomerulosclerosis not included (box), and the patients with each type of data: all patients (dark bars) and patients without a history of diabetes (light bars); right, median BMI (interquartile range) and obese patients (BMI of 25 $kg/m^2$ or more); plasma, collected within 7 days of the biopsy; below, the 56 living donor controls with each type of data, with bars on the scale of the controls (no control had plasma collected at biopsy or follow-up). **b**, Combinations of the data available (joined dots) and the number of patients with each combination (bars, square-root scale). **c**, BMI by diagnosis (half-violins, points, median and interquartile range); dashed lines, 23 and 25 $kg/m^2$; right, patients with a BMI below 23, 23 to 24.9 and 25 $kg/m^2$ or more. BMI, body mass index; FSGS, focal segmental glomerulosclerosis; IgAN, IgA nephropathy; IQR, interquartile range; MCD, minimal change disease; MN, membranous nephropathy; PAS, periodic acid–Schiff.

### Supplementary Figure S2

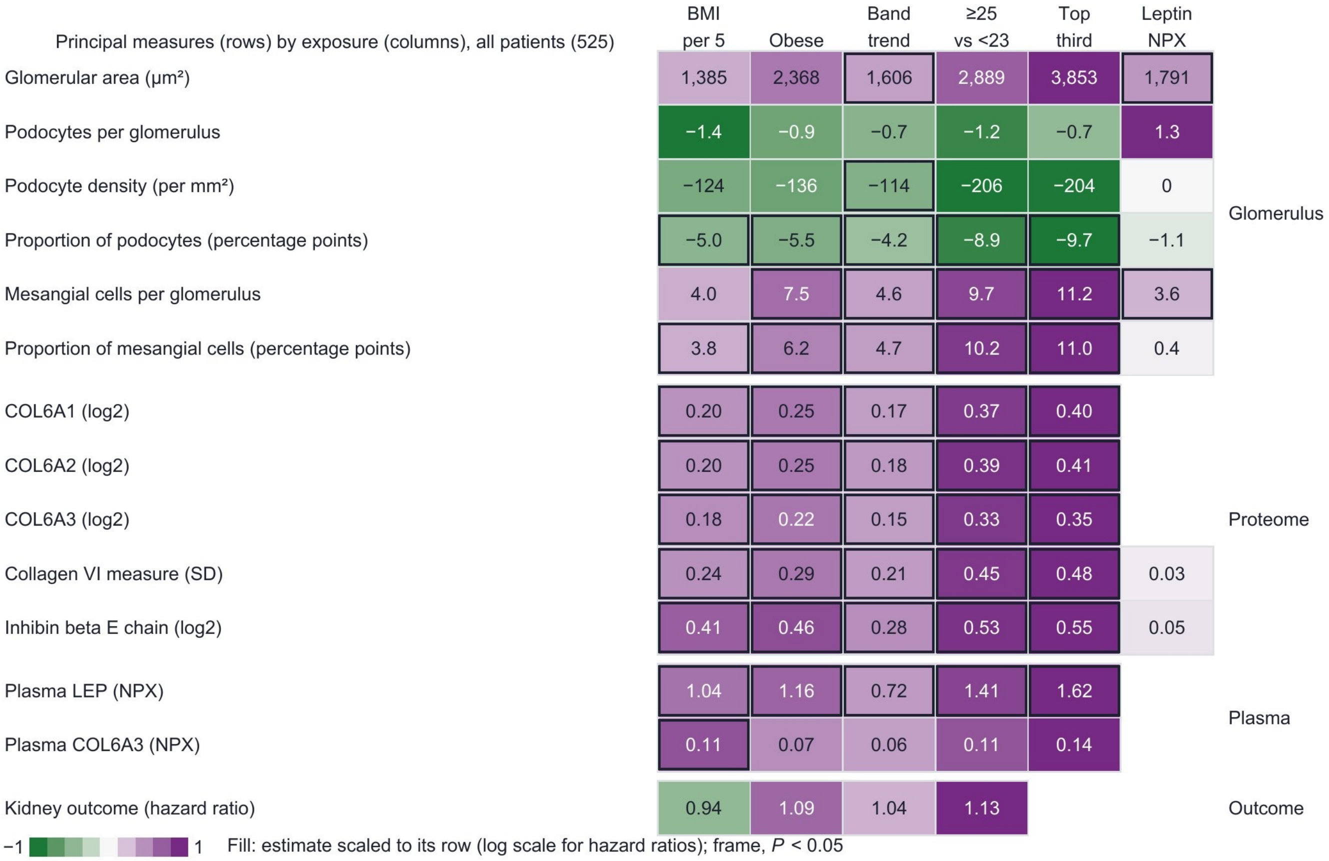

| Principal measures (rows) by exposure (columns), all patients (525) | BMI per 5 | Obese | Band trend | ≥25 vs <23 | Top third | Leptin NPX | |
|---|---|---|---|---|---|---|---|
| Glomerular area (μm²) | 1,385 | 2,368 | 1,606 | 2,889 | 3,853 | 1,791 | Glomerulus |
| Podocytes per glomerulus | −1.4 | −0.9 | −0.7 | −1.2 | −0.7 | 1.3 | |
| Podocyte density (per mm²) | −124 | −136 | −114 | −206 | −204 | 0 | |
| Proportion of podocytes (percentage points) | −5.0 | −5.5 | −4.2 | −8.9 | −9.7 | −1.1 | |
| Mesangial cells per glomerulus | 4.0 | 7.5 | 4.6 | 9.7 | 11.2 | 3.6 | |
| Proportion of mesangial cells (percentage points) | 3.8 | 6.2 | 4.7 | 10.2 | 11.0 | 0.4 | |
| COL6A1 (log2) | 0.20 | 0.25 | 0.17 | 0.37 | 0.40 | | Proteome |
| COL6A2 (log2) | 0.20 | 0.25 | 0.18 | 0.39 | 0.41 | | |
| COL6A3 (log2) | 0.18 | 0.22 | 0.15 | 0.33 | 0.35 | | |
| Collagen VI measure (SD) | 0.24 | 0.29 | 0.21 | 0.45 | 0.48 | 0.03 | |
| Inhibin beta E chain (log2) | 0.41 | 0.46 | 0.28 | 0.53 | 0.55 | 0.05 | |
| Plasma LEP (NPX) | 1.04 | 1.16 | 0.72 | 1.41 | 1.62 | | Plasma |
| Plasma COL6A3 (NPX) | 0.11 | 0.07 | 0.06 | 0.11 | 0.14 | | |
| Kidney outcome (hazard ratio) | 0.94 | 1.09 | 1.04 | 1.13 | | | Outcome |



**Principal measures for the six codings of adiposity.** Estimates of the principal glomerular, glomerular proteome, plasma and kidney outcome measures (rows) for BMI per 5 $kg/m^2$, obesity, the trend per BMI band, a BMI of 25 $kg/m^2$ or more against below 23 $kg/m^2$, the highest against the lowest third of BMI and plasma leptin per 1 NPX (columns) in all patients; printed, estimate per unit of the exposure (hazard ratio for the outcome row); fill, estimate scaled to the largest absolute value of the row; frame, $P < 0.05$; blank, not estimated. BMI, body mass index; NPX, normalized protein expression.

### Supplementary Figure S3

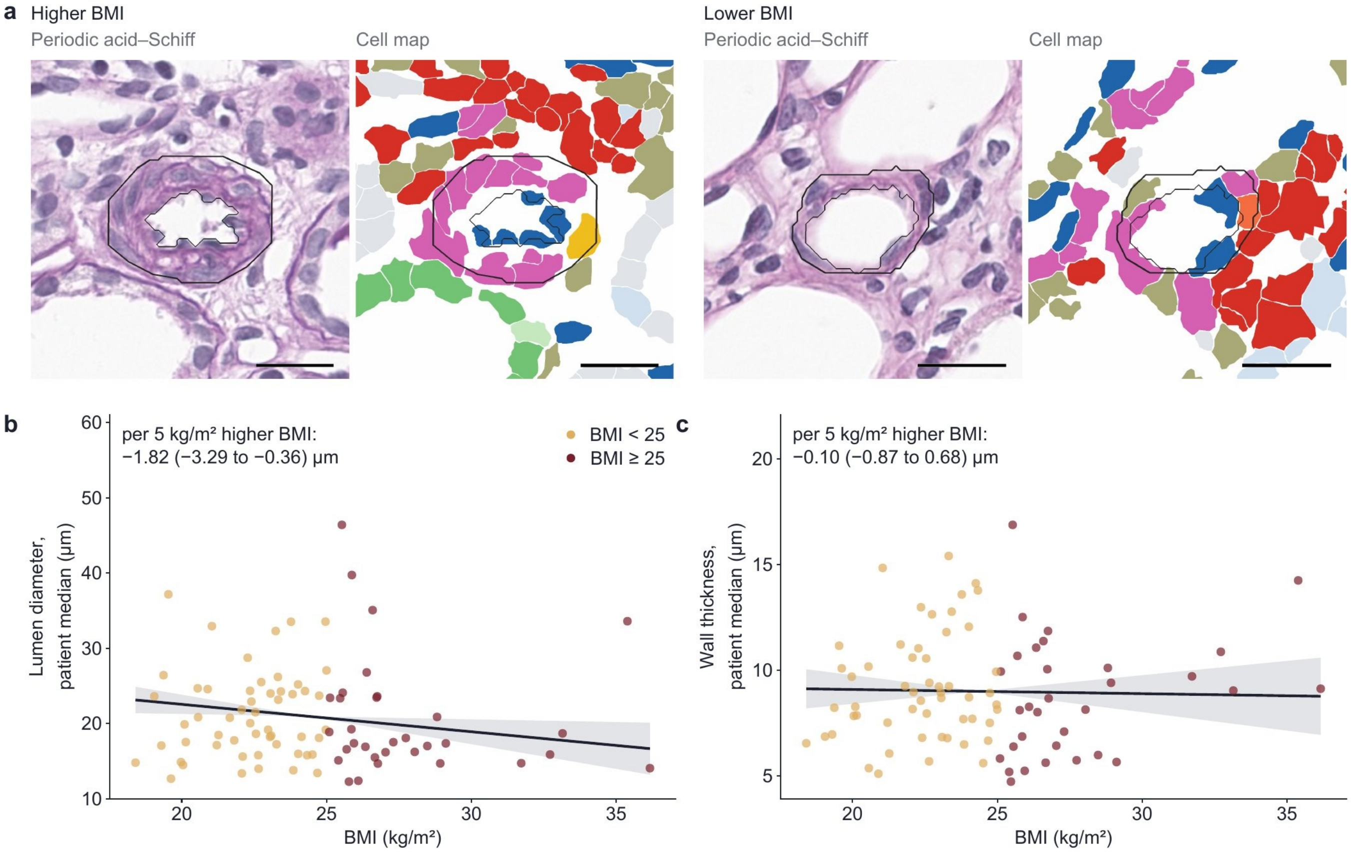



**Arterioles away from the glomerular hilum according to body mass index.** **a**, Periodic acid–Schiff image (left) and cell map of the same window (right) of one arteriole of a patient with a higher and one of a patient with a lower BMI; outer contour, thick line; lumen, thin line; cell map, vascular smooth muscle cells magenta, endothelial cells blue, fibroblasts olive, immune cells red and orange, mesangial cells teal, podocytes purple, parietal epithelial cells light blue, juxtaglomerular cells yellow, proximal tubular cells light green, injured proximal tubular cells green, thick ascending limb cells pale blue, other cells gray. Scale bars, 20 µm. **b**, **c**, Lumen diameter and wall thickness against BMI; points, patient medians (86 patients, 1,514 arterioles); line and band, slope per 5 $kg/m^2$ of the mixed model of arterioles and 95% confidence interval; printed, estimate (95% confidence interval); point color, BMI below 25 and of 25 $kg/m^2$ or more. BMI, body mass index.

### Supplementary Figure S4

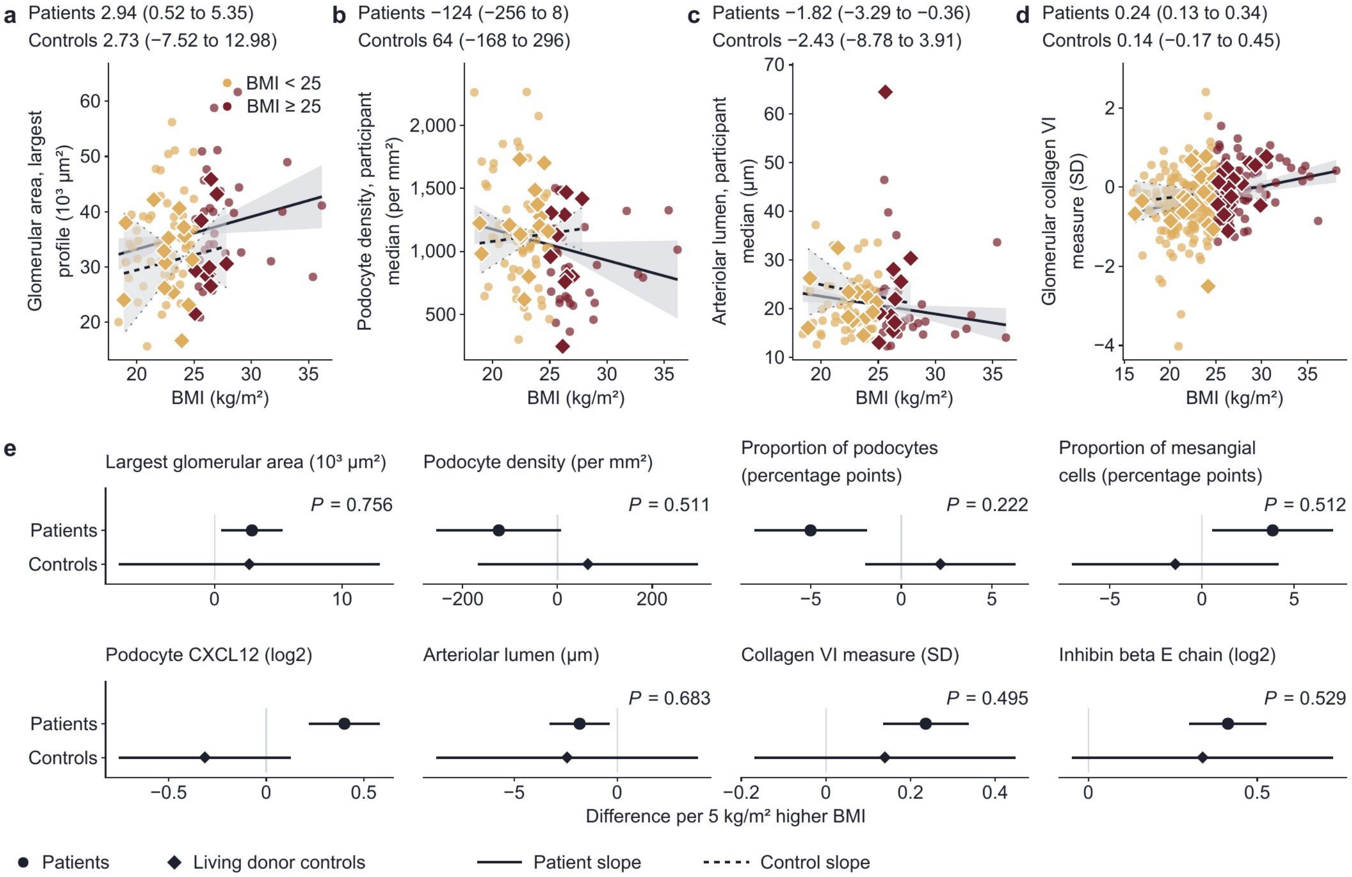



**Body mass index in living donor controls.** **a–d**, Glomerular area of the largest profile (**a**; 87 patients, 24 controls), podocyte density (**b**; participant medians), lumen diameter of arterioles away from the glomerular hilum (**c**; participant medians; 86 patients, 23 controls) and glomerular collagen VI measure (**d**; 309 patients, 49 controls) against BMI; circles, patients; diamonds, living donor controls; color, BMI below 25 and of 25 $kg/m^2$ or more; line and band, slope per 5 $kg/m^2$ of each group and 95% confidence interval (patients solid, controls dashed, the control band outlined and drawn over the patients); above each panel, estimate (95% confidence interval) in patients and controls, in **a** in $10^3$ $µm^2$. **e**, Differences per 5 $kg/m^2$ with 95% confidence intervals in patients and living donor controls for the largest glomerular area, podocyte density, the proportions of podocytes and of mesangial cells, podocyte *CXCL12*, the arteriolar lumen, the collagen VI measure and the inhibin beta E chain, with the $P$ for a different slope in controls (not estimated for podocyte *CXCL12*, whose gene models of controls were fitted apart from those of the patients). BMI, body mass index.
